# From NMR Metabolic Profiles to Non-Invasive Screening: A Machine Learning Approach to Inflammatory Bowel Disease

**DOI:** 10.64898/2026.12.04.26369078

**Authors:** Lorenzo Minnai, Cristina Piras, Massimo Claudio Fantini, Matteo Ceccarelli, Luigi Atzori, Stefan Milenkovic

## Abstract

The development of non-invasive approaches for identifying inflammatory bowel disease (IBD) could help prioritize patients for further clinical investigation. Nuclear magnetic resonance (NMR) spectroscopy provides a reproducible representation of the metabolic composition of biological samples, but disease-associated patterns may be subtle, heterogeneous, and difficult to recognize using conventional statistical analyses. Here, we investigated whether machine learning could extract clinically informative signatures from fecal and urinary NMR spectra and distinguish patients with Crohn’s disease or ulcerative colitis from healthy controls. The study included 176 fecal and 185 urinary spectra, which were analyzed using unsupervised clustering, supervised classification, feature-attribution methods, and reconstruction-based neural networks. Although group-level statistical analysis and K-means clustering revealed substantial overlap between clinical groups, supervised models identified recurrent discriminative spectral regions. Among the conventional classifiers, XGBoost achieved cross-validated accuracies of 0.863 and 0.859 and AUC values of 0.902 and 0.908 for fecal and urinary spectra, respectively. Reconstruction-based models also produced high IBD detection rates. The one-dimensional convolutional autoencoder detected 90.6% of fecal and 96.1% of urinary IBD spectra, while the multiscale hybrid convolutional autoencoder detected 96.9% and 99.2%, respectively. These values represent IBD detection rates rather than overall diagnostic accuracies because the evaluation sets did not include independent healthy-control samples. Exploratory analysis of the hybrid model’s latent representations showed organization associated with clinical-group status, although substantial overlap remained and no quantitative discrimination between Crohn’s disease and ulcerative colitis was established. These findings demonstrate that machine learning can uncover disease-associated information within complex NMR profiles and support the further development of fecal and urinary-NMR-based approaches for non-invasive IBD screening or triage. Validation in larger, independent, and clinically diverse cohorts will be essential to establish the robustness and translational value of these approaches.

## 1. Introduction

Ulcerative colitis (UC) and Crohn’s disease (CD) are the two main types of inflammatory bowel disease (IBD). Differentiating between them can be challenging because they share similar clinical symptoms. Both may lead to complications, including intestinal ulceration and an increased risk of colorectal cancer in patients with longstanding colonic inflammation[1]. Their impact also extends beyond the gastrointestinal tract, affecting patients’ psychological and emotional well-being and potentially contributing to mental health disorders[2].

Despite their clinical similarities, UC and CD differ in the location, distribution, and depth of intestinal inflammation. UC is restricted to the colon, primarily affects the mucosal layer, and typically presents as continuous inflammation extending proximally from the rectum. In contrast, CD can affect any part of the gastrointestinal tract, may involve the entire thickness of the intestinal wall, and is commonly characterized by discontinuous areas of inflammation[3].

Although the exact causes of both diseases remain unclear, their development is associated with a dysregulated immune response involving interactions among genetic susceptibility, environmental factors, and the intestinal microbiota[1]. Associated changes include a reduced abundance of beneficial bacterial taxa and an increased abundance of potentially harmful microorganisms[4], altered bile acid metabolism with increased levels of primary bile acids and decreased levels of secondary bile acids[5], disruption of the intestinal barrier, and increased oxidative stress, which may contribute to DNA damage in inflamed tissues[6]. These diverse biological processes[7] may be reflected in metabolite concentrations across biological samples, providing a rationale for investigating disease-associated metabolic profiles.

The diagnosis of IBD typically combines clinical assessment, laboratory investigations, endoscopy, histological analysis, and, when appropriate, imaging. Ileocolonoscopy with biopsies remains central to establishing the diagnosis and differentiating between UC and CD[8, 9]. However, endoscopic procedures are invasive, relatively expensive, and time-consuming; they also require specialized personnel and carry a risk of complications[10, 11]. Consequently, there is considerable interest in additional non-invasive approaches to support early disease detection, patient screening, and clinical decision-making. Machine learning (ML) can support these efforts by identifying complex patterns in biomedical data that are difficult to detect using conventional analytical methods.[12].

Previous studies have explored ML-based IBD identification using routinely available laboratory measurements. For example, Kraszewski et al.[13] developed predictive models based on blood, urine, and fecal laboratory parameters, reporting high average precision in distinguishing patients with CD or UC from non-IBD controls. These findings illustrate the potential of ML to integrate multiple biological indicators, although predefined laboratory measurements do not directly capture the broader metabolic information contained in biological samples.

A complementary strategy is metabolomics, which examines multiple metabolites simultaneously to investigate biochemical alterations associated with IBD. Fecal and urinary profiles may provide complementary information: fecal metabolites reflect processes within the intestinal environment, including microbial metabolism and host–microbiota interactions, whereas urinary metabolites reflect systemic metabolic processes and the excretion of compounds derived from both host and microbial metabolism. Previous investigations have used different biological matrices and analytical platforms, including nuclear magnetic resonance (NMR) spectroscopy and mass spectrometry[14]. Early urinary NMR studies demonstrated the potential to distinguish IBD patients from healthy controls, while highlighting confounding factors, including previous surgery, in comparisons between CD and UC[15]. More recent work has emphasized the potential of fecal metabolomics for biomarker discovery and biological interpretation[16]. Combining metabolomic profiling with ML offers further opportunities for IBD prediction. For example, Lei and colleagues[17] used targeted urinary metabolomics with UHPLC–MS/MS to quantify 49 metabolites involved in central carbon metabolism and evaluated several ML classifiers. Such targeted approaches provide valuable biochemical information but require the selection and quantification of specific metabolites before classification.

Alternatively, ML algorithms can be applied directly to NMR spectral profiles without prior identification or targeted quantification of individual metabolites[18, 19]. This approach, commonly referred to as metabolic fingerprinting, uses spectral intensity patterns across multiple chemical-shift regions and has been widely investigated in metabolomics-based classification studies[20, 21]. Analysis of the full NMR spectrum allows information from multiple regions to be considered simultaneously, including signals that cannot be reliably assigned to specific compounds. This strategy may be particularly relevant for metabolically heterogeneous diseases such as IBD, in which alterations can involve interconnected pathways rather than individual metabolites[22].

Metabolite identification and quantification in feces and urine can be challenging because of spectral overlap and chemical-shift variability. Spectral binning offers a practical way of extracting reproducible features for multivariate analysis[23, 24], allowing initial classification independently of metabolite assignment[20, 25]. Spectral acquisition and preprocessing remain necessary, as are subsequent chemical interpretation and validation. Metabolic fingerprinting therefore complements metabolite-based approaches, which are essential to understand the biological significance of observed alterations and validating candidate biomarkers.

In this study, we compare ML strategies for identifying IBD-associated patterns directly from binned fecal and urinary NMR spectra. Conventional supervised classifiers are evaluated for their ability to distinguish IBD patients from healthy controls, with an emphasis on predictive performance and the identification of discriminative spectral regions through feature-attribution analyses. In parallel, we investigate reconstruction-based neural networks as an anomaly-detection strategy, using autoencoders trained exclusively on healthy-control spectra to detect disease-associated alterations through reconstruction errors[26, 27]. Fecal and urinary spectra are analyzed independently to examine the influence of the biological matrix onclassification performance. The primary focus is methodological evaluation, including the factors that influence predictive performance. Further validation in independent cohorts is required before these approaches can be considered for clinical screening.

## 2. Materials and Methods

### 2.1 Study Cohort and Sample Collection

The study included NMR spectra obtained from fecal and urinary samples collected from healthy controls and patients with inflammatory bowel disease (IBD), including Crohn’s disease and ulcerative colitis. The samples were collected in collaboration with the Gastroenterology Unit of the University Hospital of Cagliari.

The study was approved by the Independent Ethics Committee of the University Hospital of Cagliari (Comitato Etico Indipendente della A.O.U. di Cagliari, Via Ospedale 54, 09124 Cagliari, Italy; approval number: PG/2014/11480). All procedures involving human participants were conducted in accordance with the principles of the Declaration of Helsinki and its subsequent amendments. Written informed consent was obtained from all participants before their inclusion in the study.

Urine and fecal samples were collected from 185 and 176 participants, respectively, resulting in 168 matched urine and fecal sample pairs and 17 other individuals. Each NMR spectrum represented an individual biological sample. Among the 176 spectra for feces we have: 49 are from healthy controls, 48 from patients with Crohn’s disease, and 79 from patients with ulcerative colitis. Among the 185 spectra for urines we have: 58 from healthy controls, 52 with Crohn’s disease and 75 from patients with ulcerative colitis.

IBD diagnoses were established based on a comprehensive clinical evaluation supported by endoscopic, histopathological, and radiological findings. Disease activity was assessed using established scoring systems, including the Crohn’s Disease Endoscopic Index of Severity (CDEIS) and the Rutgeerts score for Crohn’s disease, and the Mayo score for ulcerative colitis patients. Healthy controls were recruited from the local population. The mean age was 40.7 ± 13.0 years in Healthy controls, 48.8 ± 13.0 years in Crohn’s Disease patients, and 47.3 ± 12.0 years in ulcerative colitis patients. At enrollment, patients were receiving different therapeutic regimens, including mesalazine, sulfasalazine, corticosteroids, azathioprine, and biological agents (infliximab or adalimumab). Disease localization varied across patients, involving the ileum, colon, or both in CD, and different colonic segments in UC. Participants younger than 20 or older than 80 years, pregnant women, and individuals with recent antibiotic or probiotic use were excluded from the study. All participants received standardized instructions and collection kits for biological sample collection. Feces and urine samples were obtained from each participant and delivered to the laboratory within three hours of collection. For the primary binary analyses, Crohn’s disease and ulcerative colitis samples were combined into a single IBD group.

For fecal samples preparation, frozen fecal samples (300 mg) were extracted with 1 mL of cold methanol/water (80:20, v/v) and vortexed. After incubation for 30 minutes, the samples were centrifuged at 16,873 ×g for 10 minutes at 4 °C. An aliquot of the supernatant (300 µL) was collected and dried under vacuum overnight using a SpeedVac concentrator. For NMR analysis, dried hydrophilic fecal extracts were re-dissolved with 650 µL of 100 mM KH2PO4/D2O buffer pH 7.2 (99,8%, Cambridge Isotope Laboratories Inc, Andover, USA) and 50 µL of internal standard solution 5 mM (sodium 3trimethylsilyl-propionate-2,2,3,3,-d4, TSP, 98 atom % D, Sigma-Aldrich, Milan, Italy). An aliquot of 650 µL was transferred to 5-mm NMR tubes.

For urine samples preparation, urine samples (800 µL) were transferred into cryovials, and 8 µL of a 1% aqueous NaN_3_ solution was added to prevent bacterial growth. Before NMR analysis, urine samples were centrifuged at 12,000 ×g for 10 min at 4 °C to remove particulate matter. Subsequently, 630 µL of the supernatant was mixed with 70 µL of potassium phosphate buffer (1.5 M, pH 7.4) prepared in D_2_O and containing sodium 3-(trimethylsilyl)propionate-2,2,3,3-d_4_ (TSP) as an internal standard (98 atom% D, Sigma-Aldrich, Milan, Italy). Finally, 650 µL of the mixture was transferred into 5 mm NMR tubes for ^1^H-NMR analysis.

### 2.2 NMR Acquisition and Spectral Processing

^1^H-NMR spectra were recorded using a Varian UNITY INOVA 500 spectrometer (Agilent Technologies, CA, USA), operating at a proton frequency of 499.839 MHz and equipped with a 5 mm double-resonance probe. ^1^H-NMR spectra of fecal and urine samples were acquired using different acquisition parameters. For fecal samples, spectra were recorded at 300 K with a spectral width of 6000 Hz, a 90° pulse, an acquisition time of 2 s, and a relaxation delay of 2 s. A total of 256 transients were acquired. For urine samples, ^1^H-NMR spectra were acquired using a standard one-dimensional NOESY pulse sequence with water suppression. The acquisition parameters included a spectral width of 6000 Hz, a 90° pulse, an acquisition time of 2 s, a relaxation delay of 3 s, and a mixing time of 100 ms. A total of 256 transients were collected into 64K data points.

^1^H-NMR spectra were processed using ACD/Labs Processor Academic Edition (Advanced Chemistry Development, Toronto, ON, Canada). All spectra were manually phased, baseline corrected, and referenced to the TSP signal at 0.00 ppm. For fecal samples, ^1^H-NMR spectra were divided into consecutive bins of 0.01 ppm over the spectral range of 0.50-8.66 ppm. The region between 4.74 and 4.94 ppm was excluded to avoid interference from residual water signals and variations in water suppression. For urine samples, the spectral region between 4.7 and 6.5 ppm, containing residual water and urea signals, was excluded from the analysis. The remaining regions (0.5-4.7 ppm and 6.5-9.5 ppm) were integrated using the intelligent bucketing function in ACD/Labs. A bucket width of 0.04 ppm with 50% looseness was applied, allowing bucket widths to vary between 0.02 and 0.06 ppm. This method adjusts bucket boundaries according to local spectral minima, reducing the effects of small chemical shift variations and allowing the integration of individual signals within the same bucket.

Following spectral processing and binning, the fecal dataset contained 186 spectral features, whereas the urinary dataset contained 160 spectral features.

### 2.3 Dataset Construction and Preprocessing

The fecal and urinary spectra were analyzed as two independent datasets. For the primary binary classification task, samples from patients with Crohn’s disease and ulcerative colitis were combined into a single IBD group.

Each spectrum was normalized to its total spectral intensity. Specifically, the intensity of each spectral bin was divided by the sum of the intensities across the complete spectrum, such that the normalized intensities summed to one. This normalization reduced differences in overall signal magnitude and facilitated comparison among spectra acquired from different samples [28].

Additional feature scaling was applied according to the requirements of the individual algorithms. Before logistic-regression analysis, the spectral features were standardized by subtracting the feature mean and dividing by its standard deviation. The same standardization procedure was applied before principal component analysis. For the reconstruction-based neural networks, min–max scaling was used to transform the spectral features to the range between 0 and 1. The minimum and maximum values used for this transformation were determined from the corresponding training data.

K-means clustering, random forest, and XGBoost were applied to the total-intensity-normalized spectra without additional feature scaling. The preprocessing procedures were performed independently for the fecal and urinary datasets.

### 2.4 Exploratory and Unsupervised Analysis

Exploratory statistical analysis was performed separately for the healthy-control and IBD groups. For each spectral bin, the mean, standard deviation, skewness, and kurtosis of the intensity distribution were calculated [29, 30]. These comparisons were descriptive only; no bin-wise hypothesis tests were performed. The descriptors were used to identify spectral regions exhibiting group-level differences in average intensity, variability, distributional asymmetry, or the occurrence of extreme values.

Unsupervised analysis was performed using K-means clustering. Euclidean distance was used to quantify similarity between spectra. Candidate solutions containing between 1 and 14 clusters were evaluated, and the number of clusters was selected by visually identifying the elbow in the resulting inertia curve. K-means was initialized using the random initialization method, with the random seed set to 42. All other K-means parameters, including the number of initializations, maximum number of iterations, and convergence tolerance, were retained at their scikit-learn default values.

K-means was first applied directly to the total-intensity-normalized spectral features, without additional scaling or dimensionality reduction. A second clustering analysis was performed following feature standardization and principal component analysis (PCA) [31]. The number of principal components was selected as the minimum required to retain 99% of the total variance. This criterion resulted in 18 principal components for the fecal dataset and six principal components for the urinary dataset. K-means was then applied to the resulting PCA representations, again evaluating between 1 and 14 clusters and selecting the elbow point visually.

The resulting clusters were compared with the available clinical labels to assess whether the unsupervised organization of the spectra corresponded to healthy-control, Crohn’s disease, or ulcerative colitis status. Clinical labels were not used during PCA or cluster construction.

### 2.5 Supervised Machine-Learning Models

Three supervised algorithms were evaluated for binary discrimination between healthy-control and IBD spectra: logistic regression, random forest, and extreme gradient boosting (XGBoost). Logistic regression and random forest were implemented using scikit-learn [32], whereas gradient-boosted decision trees were implemented using XGBoost [33]. The fecal and urinary datasets were modeled independently. A random seed of 42 was used where supported by the respective implementation.

In the model implementation, healthy-control spectra were assigned to the negative class (label 0), whereas spectra from patients with Crohn’s disease or ulcerative colitis were combined into a single IBD class and assigned to the positive class (label 1). This convention was retained consistently during supervised-model training and evaluation.

For logistic regression, the spectral features were standardized before model fitting. Models were trained using the `saga` solver, with the maximum number of iterations set to 5000. The inverse regularization strength was varied according to

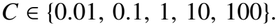

The evaluated regularization schemes were *ℓ*_1_, *ℓ*_2_, elastic-net, and no regularization. For elastic-net models, the tested *ℓ*_1_ ratios were 0.25, 0.50, and 0.75. No class weighting was applied, and the corresponding scikit-learn parameter was retained at its default value.

For random forest classification, the number of decision trees was varied among 100, 300, and 500. The evaluated maximum tree depths were 5, 10, 20, 30, 40, and no imposed maximum. The minimum number of samples required to split an internal node was varied among 2, 5, and 10, whereas the minimum number of samples required in a terminal leaf was varied among 1, 3, and 5. The number of features considered at each split was determined using either the square-root or log_2_ criterion. Split quality was evaluated using either Gini impurity or entropy. No class weighting was applied.

For XGBoost classification, the objective function was set to `binary:logistic`, and accuracy was used to rank the models during hyperparameter optimization. The number of estimators was varied among 100, 300, and 500, and the learning rate was selected from 0.001, 0.1, 0.3, 0.5, and 1. Maximum tree depths of 4, 6, and 8 were evaluated. The `scale_pos_weight` parameter was set either to 1 or to the ratio between the numbers of samples assigned to the negative and positive classes.

The corresponding ratios were 0.386 for the fecal dataset and 0.457 for the urinary dataset. The regularization parameters *α, λ*, and *γ* were each evaluated at values of 0.1, 1, and 10. The tree-construction, row-subsampling, and column-subsampling parameters were retained at their XGBoost default values, and early stopping was not used.

For each algorithm, all specified hyperparameter combinations were evaluated through grid-search optimization. Models were ranked according to their mean cross-validated accuracy, and the highest-ranking configuration was retained separately for the fecal and urinary datasets.

### 2.6 Reconstruction-Based Neural Network Models

Three reconstruction-based neural network architectures were evaluated: a fully connected autoencoder, a one-dimensional convolutional autoencoder, and a multiscale hybrid convolutional autoencoder. All architectures were implemented using TensorFlow/Keras [34] and trained to reconstruct min–max-scaled NMR spectra. The scaling parameters were derived from the healthy-control training data. Mean squared error (MSE) was used as the reconstruction loss.

#### 2.6.1 Fully Connected Autoencoder

The first architecture was a symmetric, fully connected autoencoder. The input and output layers contained 186 nodes for the fecal dataset and 160 nodes for the urinary dataset, corresponding to the respective numbers of spectral bins. The encoder contained dense layers with 512, 256, 128, and 64 nodes, followed by a bottleneck containing 32 nodes. The decoder mirrored this structure, containing 64, 128, 256, and 512 nodes before the output layer reconstructed the complete input spectrum.

Dropout regularization was applied after the encoder layers with rates of 0.30, 0.10, 0.10, and 0.05, respectively. No dropout was applied to the bottleneck. In the decoder, the dropout sequence mirrored that of the encoder, except that a dropout rate of 0.20 was applied to the final 512-node layer preceding the output.

Candidate activation functions included the rectified linear unit (ReLU), hyperbolic tangent, swish, and sigmoid functions. Activation functions were varied independently for selected encoder, bottleneck, decoder, and output layers.

The fully connected autoencoder was trained for 200 epochs using a batch size of 32. Optimization was performed using Adam with a learning rate of 0.001, *β*_1_ = 0.9, *β*_2_ = 0.999, and *ϵ* = 10^−7^. The representation of that model is on Fig. 1A.

**Figure 1.**
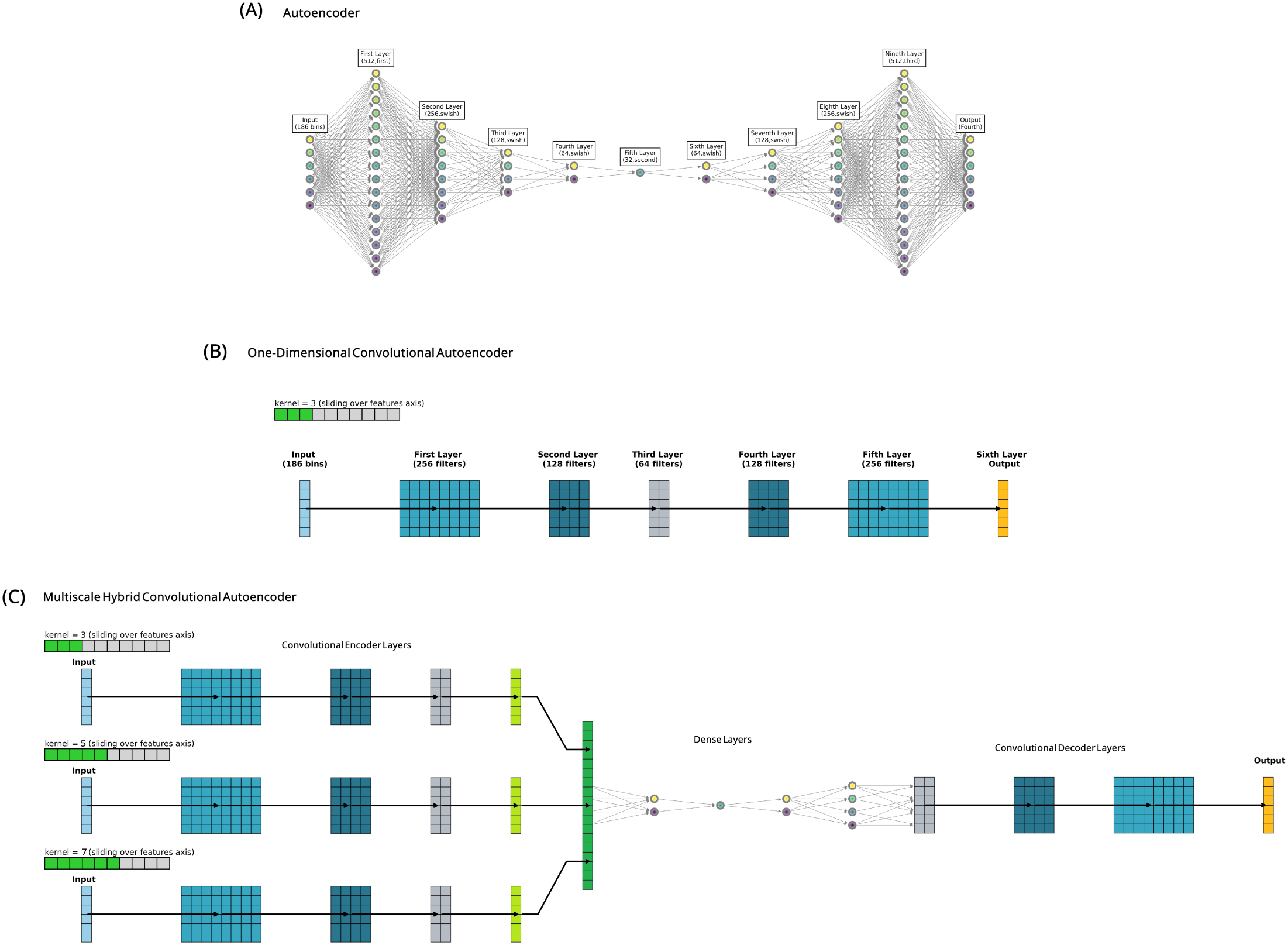
Representation of our neural networks models: **(A)** Fully Connected Autoencoder; **(B)** One-Dimensional Convolutional Autoencoder, **(C)** Multiscale Hybrid Convolutional Autoencoder.

#### 2.6.2 One-Dimensional Convolutional Autoencoder

A one-dimensional convolutional autoencoder was used to capture local relationships between neighboring spectral bins. The encoder contained convolutional layers with 256, 128, and 64 filters, respectively. The decoder followed the inverse structure, with convolutional layers containing 128 and 256 filters, followed by an output layer that reconstructed one value for each input spectral bin.

All convolutional operations used a stride of 1 and `same` padding, thereby preserving the spectral sequence length throughout the network. Pooling operations were not used. No custom weight initialization was specified, and the corresponding TensorFlow/Keras defaults were retained. Batch normalization and additional regularization methods were not applied.

Kernel sizes of 3 and 5 were evaluated together with different combinations of ReLU, hyperbolic tangent, swish, and sigmoid activation functions. Models were trained for either 50 or 100 epochs using a batch size of 32. The convolutional autoencoder was optimized using Adam and MSE as the reconstruction loss. The representation of that model is on Fig. 1B.

#### 2.6.3 Multiscale Hybrid Convolutional Autoencoder

The final architecture combined a multibranch convolutional encoder, a dense autoencoder, and a single-branch convolutional decoder. The convolutional encoder comprised three parallel branches, each containing four convolutional layers. The first layers of the three branches used fixed kernel sizes of 3, 5, and 7, respectively, allowing spectral relationships to be examined over different local ranges.

The outputs of the three convolutional branches were merged and passed through an additional convolutional layer containing one filter, followed by a flattening operation. The resulting representation was processed by a dense autoencoder consisting of an encoding layer, a bottleneck, and a decoding layer. A final dense layer restored the number of elements required to represent the complete spectrum, after which the output was reshaped and passed to the convolutional decoder. The decoder contained four convolutional layers, with one filter in the final reconstruction layer. The numbers of filters in the decoder mirrored those selected for the encoder.

Hyperparameter optimization was performed using Optuna over 250 trials. Separate Optuna studies were performed for the fecal and urinary datasets using the same general architecture. The input sequence lengths and reconstructed outputs differed according to the number of features in each dataset.

The dimensions of the convolutional and dense layers were optimized sequentially. Denoting the numbers of filters in the first three convolutional layers as *f*_1_, *f*_2_, and *f*_3_, the size of the external dense layer as *d*, and the bottleneck dimension as *l*, the search boundaries were defined as

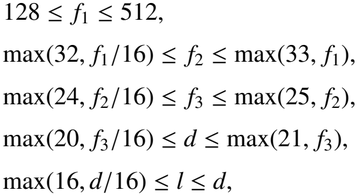

with the corresponding boundaries converted to integer values during implementation. The decoder used *f*_3_, *f*_2_, and *f*_1_ filters in reverse order before the final reconstruction layer.

The kernel size used in the remaining encoder layers and the kernel size used in the decoder were optimized independently between 3 and 13. Candidate activation functions for the convolutional layers were ReLU, hyperbolic tangent, exponential linear unit (ELU), and scaled exponential linear unit (SELU). ReLU, ELU, and SELU were evaluated for the dense layers. Candidate output activation functions included sigmoid, linear, ReLU, hyperbolic tangent, ELU, and SELU.

The number of training epochs was varied between 10 and 250, and batch sizes of 16, 32, and 64 were evaluated. The learning rate was optimized between 10^−5^ and 10^−2^. Adam was used as the optimizer and MSE as the reconstruction loss. The validation loss was used as the Optuna objective, and the trial with the lowest validation loss was retained. The sampler and pruning strategy were not configured explicitly and therefore followed the Optuna defaults. The representation of that model is on Fig. 1C.

### 2.7 Model Training and Validation

Because of the limited dataset size, logistic regression, random forest, and XGBoost were trained and evaluated using 20-fold cross-validation [35]. The cross-validation procedure was invoked through `GridSearchCV`. Because the models were classifiers with binary target labels, stratified folds were generated by default, preserving the approximate proportions of healthy-control and IBD spectra within each fold. The folds were not shuffled.

In each iteration, 19 folds were used for model training and the remaining fold was used for evaluation, such that every spectrum was included in a held-out fold once. Hyperparameter combinations were ranked according to their mean cross-validated accuracy, and the highest-ranking configuration was retained separately for the fecal and urinary datasets.

For logistic regression, feature standardization was performed on the complete dataset before cross-validation. Consequently, the feature means and standard deviations used for scaling included information from spectra subsequently assigned to held-out folds. In addition, hyperparameter selection and performance estimation were conducted using the same 20-fold cross-validation results. The reported supervised-model performance should therefore be regarded as an internal exploratory estimate rather than an unbiased estimate of performance on independent data.

For the reconstruction-based neural networks, only healthy-control spectra were used for model training. For the fully connected and one-dimensional convolutional autoencoders, the available control spectra were divided into training and validation fractions of 80% and 20%, respectively. For the multiscale hybrid convolutional autoencoder, 10% of the control spectra were assigned to validation. Training was performed with shuffling enabled and a fixed random seed of 42.

A spectrum was classified as anomalous when its reconstruction error exceeded the 95th percentile of the MSE distribution calculated using all available healthy-control spectra, including those assigned to validation. Spectra with reconstruction errors below or equal to this threshold were classified as control-like, whereas spectra exceeding the threshold were classified as IBD-like.

All available spectra from patients with Crohn’s disease or ulcerative colitis were used as the IBD evaluation set. Because this set contained no held-out healthy-control spectra, the proportion of IBD spectra exceeding the anomaly threshold represents the IBD detection rate, equivalent to sensitivity under the present design. It does not represent overall accuracy and does not provide an independent estimate of specificity or false-positive rate.

Spectra were treated as independent observations during data partitioning, without grouping by participant. Therefore, if multiple spectra of the same sample type originated from the same participant, they could have been assigned to different partitions. Paired fecal and urinary spectra were analyzed in separate modality-specific models.

Before each neural-network training run, the Keras backend session was cleared to remove the state retained from previously trained models.

### 2.8 Model Interpretation and Performance Evaluation

The contribution of individual spectral bins to supervised classification was examined using model-specific feature-importance measures and SHapley Additive exPlanations (SHAP) [36]. For logistic regression, feature importance was assessed using the magnitude of the fitted coefficients, while their signs were used to interpret the direction of association with the model output. For random forest, features were ranked according to their mean reduction in node impurity. For XGBoost, feature importance based on gain and frequency was examined.

SHAP values were calculated using the SHAP Python library. The `shap.LinearExplainer` interface was used for logistic regression, with the standardized dataset used to fit the model supplied as the background dataset. The `shap.TreeExplainer` interface was used for random forest and XGBoost. Following hyperparameter selection, SHAP analysis was performed on the selected fitted model for each algorithm and sample type. Global feature rankings were obtained from the mean absolute SHAP value of each spectral bin across the analyzed spectra. Signed sample-level SHAP values were used separately to determine whether individual features shifted model predictions toward IBD or healthy control.

Seven feature rankings were generated for each sample type: SHAP-based rankings for logistic regression, random forest, and XGBoost; logistic-regression coefficient magnitude; random-forest impurity importance; and XGBoost importance based on gain and frequency. For each ranking, the 20 highest-ranked spectral bins were retained. A region was included in the complete candidate-region tables when it appeared among the 20 highest-ranked features in at least three of the seven rankings. A more stringent subset was retained for the principal main-text table when a region appeared in at least five rankings and was supported by at least two different model families.

These criteria were used to identify recurrent discriminative regions while reducing reliance on a single model or interpretation method. Nevertheless, the procedure remained exploratory because the ranking thresholds were not established in advance, no numerical effect-size criterion was applied, and the resulting regions were not evaluated in an independent cohort. The identified regions were therefore treated as candidate discriminative features rather than as validated biomarkers.

Supervised-classifier performance was evaluated using accuracy, precision, recall, F1-score, specificity, receiver operating characteristic (ROC) curves, and the area under the ROC curve (AUC). Fold-specific metrics were calculated from predictions for samples held out under the final cross-validation procedure. Confusion matrices were constructed from the pooled out-of-fold predicted classes, while ROC curves and AUC values were calculated from the corresponding pooled out-of-fold prediction probabilities.

IBD was defined as the positive class (label 1) and healthy control as the negative class (label 0). Under this convention, recall represents IBD sensitivity, whereas specificity represents the proportion of healthy-control spectra correctly classified as controls. Precision and F1-score similarly refer to identification of the IBD class.

For the reconstruction-based neural networks, training and validation MSE values were monitored to evaluate reconstruction performance and potential overfitting. Under the current evaluation design, neural-network classification performance was quantified as the proportion of IBD spectra with a reconstruction error exceeding the anomaly threshold. This quantity represents the IBD detection rate, equivalent to sensitivity, rather than overall classification accuracy.

The latent representations produced by the multiscale hybrid convolutional autoencoder were additionally analyzed using PCA. One fitted hybrid model was used for each sample type: one for fecal spectra and one for urinary spectra. All available spectra of the corresponding sample type were projected through the fitted model, after which PCA was fitted separately to the complete sets of fecal and urinary latent representations. The first two principal components were used for two-dimensional visualization, while the first three were used for the corresponding three-dimensional visualization. These projections were used exclusively for exploratory visualization and not for model training, performance evaluation, or subtype classification.

## 3. Results

### 3.1 Spectral Profiles Show Limited Group-Level Separation

Group-wise comparison of the spectral distributions revealed substantial overlap between healthy-control and IBD samples in both datasets (Fig. 2). In the fecal dataset, the mean spectra were broadly similar between groups, although localized differences were visible within the approximately 6.80–7.88 ppm region (Fig. 2A). The standard deviation was generally higher among IBD spectra in several regions, indicating greater inter-sample heterogeneity within the IBD group.

**Figure 2.**
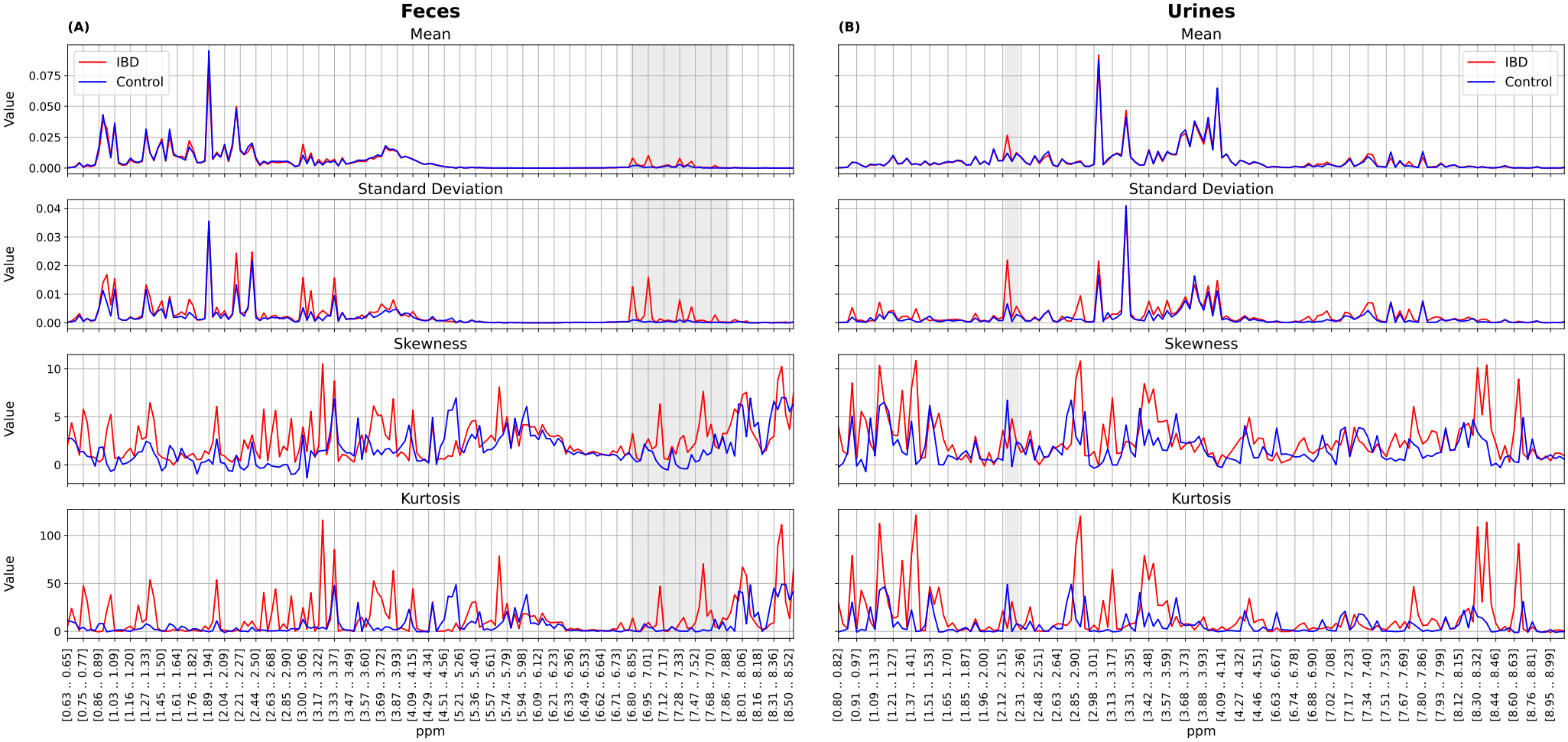
Group-wise distributions of the NMR spectral features in **(A)** fecal and **(B)** urinary samples. For each sample type, the mean, standard deviation, skewness, and kurtosis were calculated separately for healthy-control spectra (blue) and spectra from patients with inflammatory bowel disease (red). Crohn’s disease and ulcerative colitis samples were combined into a single IBD group for this analysis.

The mean urinary spectra also showed extensive overlap between healthy controls and patients with IBD (Fig. 2B). The most evident localized difference was observed between approximately 2.15 and 2.31 ppm. In contrast to the fecal dataset, the magnitude and distribution of the standard deviation were broadly comparable between the two urinary groups.

For both sample types, the distributions of several spectral bins were asymmetric. Positive skewness was more consistently observed among IBD spectra, whereas healthy-control spectra exhibited a broader range of positive and negative skewness values. Kurtosis was also elevated in multiple bins within the IBD group. However, none of these descriptive statistics alone provided clear separation between healthy-control and IBD spectra, supporting the subsequent use of multivariate and machine-learning approaches.

### 3.2 Unsupervised Analysis Reveals Heterogeneous Spectral Structure

K-means clustering did not produce a clear unsupervised separation between healthy-control and IBD spectra (Fig. 3). When clustering was applied directly to the fecal spectra, the elbow criterion identified seven clusters. Although clusters 2, 4, and 6 contained only IBD samples, most of the remaining clusters contained mixtures of healthy controls, Crohn’s disease, and ulcerative colitis samples (Fig. 3A). Moreover, IBD spectra were distributed across both IBD-only and mixed clusters, indicating substantial heterogeneity within the disease group.

**Figure 3.**
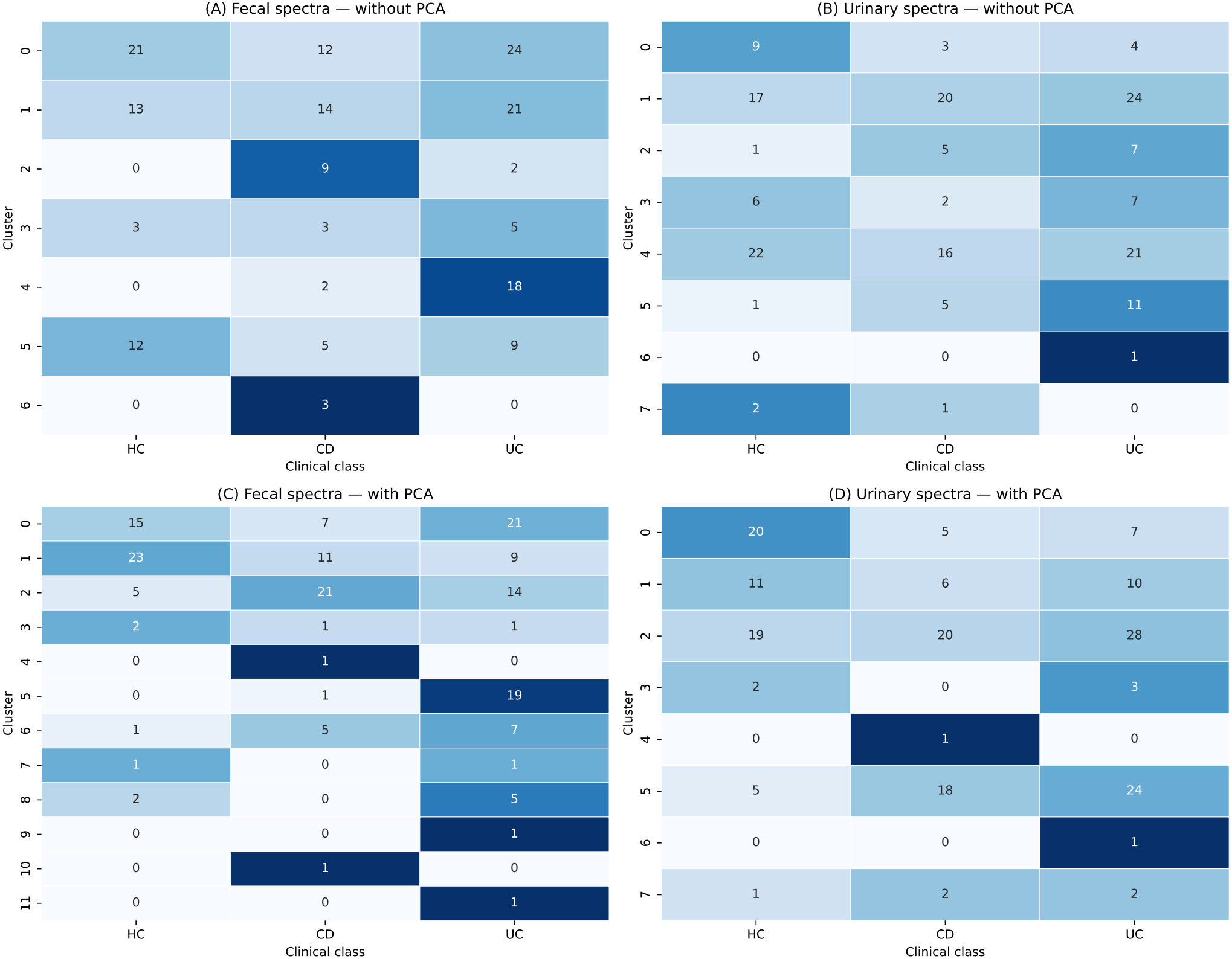
Clinical composition of the clusters identified by K-means. Cluster composition is shown for **(A)** fecal and **(B)** urinary spectra analyzed without dimensionality reduction, and for **(C)** fecal and **(D)** urinary spectra analyzed after principal component analysis. Colours represent the proportion of healthy-control, Crohn’s disease, and ulcerative colitis spectra within each cluster, while the values inside the cells indicate the corresponding sample counts.

Eight clusters were identified in the urinary dataset. Nearly all contained samples from more than one clinical group (Fig. 3B). Cluster 6 contained only one IBD spectrum and therefore did not provide evidence of a distinct disease-associated subgroup.

Dimensionality reduction before clustering did not substantially improve group separation. Retaining 99% of the total variance required 18 principal components for the fecal dataset and six for the urinary dataset. Following PCA, the elbow criterion identified 12 clusters for fecal spectra and eight clusters for urinary spectra. Several fecal clusters contained only IBD samples, but many of these clusters were small, while the largest clusters remained heterogeneous (Fig. 3C). A similar pattern was observed for urinary spectra, where the major clusters contained mixtures of healthy controls and both IBD subtypes (Fig. 3D).

Quantitative comparison between cluster assignments and clinical labels confirmed the weak correspondence observed visually. For fecal spectra, the adjusted Rand index was 0.0253 without PCA and 0.0631 following PCA, while the corresponding normalized mutual information values were 0.1070 and 0.1452. For urinary spectra, the adjusted Rand index was −0.0013 without PCA and 0.0321 following PCA, with normalized mutual information values of 0.0489 and 0.0698, respectively. Thus, PCA produced only a small increase in agreement for both datasets, and the resulting values remained close to those expected for weakly related partitions.

Overall, the unsupervised structure of the two datasets was not determined primarily by IBD status. Instead, the presence of multiple mixed clusters and the distribution of IBD samples across several groups indicate substantial spectral heterogeneity both within and between the clinical categories.

### 3.3 Supervised Models Discriminate Healthy-Control and IBD Spectra

Under the current 20-fold cross-validation procedure, all three supervised approaches distinguished IBD from healthy-control spectra, although their performance differed between algorithms and sample types (Table 1).

**Table 1.** Cross-validated performance of the supervised classifiers. Accuracy, sensitivity, and specificity are reported as the mean ± standard deviation across the 20 held-out folds. IBD was encoded as the positive class and healthy control as the negative class. Sensitivity therefore represents the proportion of IBD spectra classified correctly, whereas specificity represents the proportion of healthy-control spectra classified correctly. AUC values were calculated by pooling the corresponding out-of-fold prediction probabilities.

| **Sample type** | **Model** | **Accuracy** | **IBD sensitivity** | **Specificity** | **AUC** |
|---|---|---|---|---|---|
| Fecal | Logistic regression | 0.823 ± 0.158 | 0.851 ± 0.134 | 0.742 ± 0.340 | 0.855 |
| Fecal | Random forest | 0.825 ± 0.100 | 0.905 ± 0.107 | 0.625 ± 0.296 | 0.872 |
| Fecal | XGBoost | 0.863 ± 0.137 | 0.860 ± 0.151 | 0.867 ± 0.268 | 0.902 |
| Urinary | Logistic regression | 0.788 ± 0.116 | 0.915 ± 0.113 | 0.517 ± 0.382 | 0.837 |
| Urinary | Random forest | 0.828 ± 0.149 | 0.932 ± 0.101 | 0.592 ± 0.352 | 0.901 |
| Urinary | XGBoost | 0.859 ± 0.088 | 0.898 ± 0.118 | 0.783 ± 0.196 | 0.908 |

For fecal spectra, logistic regression achieved a mean cross-validated accuracy of 0.823 ± 0.158 and an AUC of 0.855. Random forest produced an accuracy of 0.825 ± 0.100 and an AUC of 0.872. XGBoost showed the highest overall discrimination, with an accuracy of 0.863 ± 0.137 and an AUC of 0.902 (Fig. 4A).

**Figure 4.**
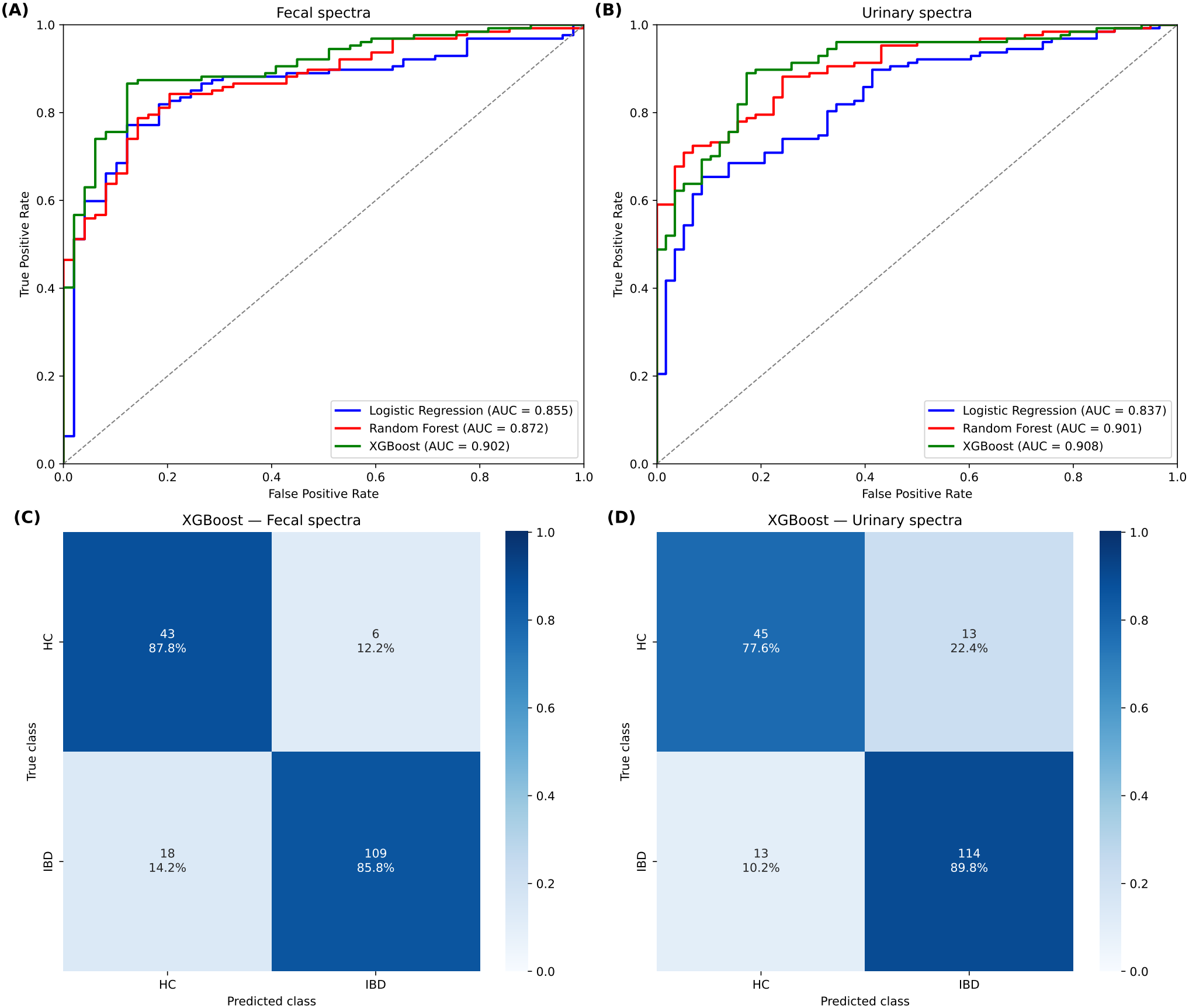
Performance of the supervised models for distinguishing IBD from healthy-control spectra. ROC curves calculated from pooled out-of-fold predictions from logistic regression, random forest, and XGBoost are shown for **(A)** fecal and **(B)** urinary spectra. The corresponding AUC values are reported in the legends. Out-of-fold confusion matrices are shown for the XGBoost models applied to **(C)** fecal and **(D)** urinary spectra. IBD was encoded as the positive class in all analyses. The dashed diagonal lines in panels A and B represent the performance expected from random classification.

For urinary spectra, logistic regression achieved an accuracy of 0.788 ± 0.116 and an AUC of 0.837. Random forest increased the accuracy to 0.828 ± 0.149 and the AUC to 0.901, whereas XGBoost again produced the highest overall performance, reaching an accuracy of 0.859 ± 0.088 and an AUC of 0.908 (Fig. 4B).

The models showed different trade-offs between IBD sensitivity and specificity. For fecal spectra, random forest provided the highest sensitivity (0.905±0.107), but this was accompanied by the lowest specificity (0.625±0.296). XGBoost provided the most balanced classification, with a sensitivity of 0.860 ± 0.151 and a specificity of 0.867 ± 0.268. Logistic regression achieved a sensitivity of 0.851 ± 0.134 and a specificity of 0.742 ± 0.340.

For urinary spectra, random forest provided the highest sensitivity (0.932 ± 0.101), but its specificity was relatively low (0.592 ± 0.352). XGBoost provided a more balanced classification, with a sensitivity of 0.898 ± 0.118 and a specificity of 0.783 ± 0.196. Logistic regression achieved a sensitivity of 0.915 ± 0.113 but the lowest specificity (0.517 ± 0.382). The out-of-fold confusion matrices for XGBoost illustrate the distributions of correct and incorrect classifications for the fecal and urinary datasets (Fig. 4C,D).

These values represent internal performance estimates obtained using the present cross-validation and hyperparameter-selection procedure. Because the same cross-validation framework was used for model selection and performance estimation, the reported values may provide optimistic estimates of performance on independent external data.

#### 3.3.1 Comparison of fecal and urinary supervised performance

The modality-specific results were similar for the strongest conventional classifier: XGBoost achieved an AUC of 0.902 for fecal spectra and 0.908 for urinary spectra, with mean cross-validated accuracies of 0.863 and 0.859, respectively (Table 1). These values indicate that the urinary spectra retained substantial disease-discriminative information in this cohort despite the different biological origins of the two matrices. However, the models were fitted and evaluated separately, and no paired statistical test or equivalence analysis was performed; consequently, the numerical similarity should not be interpreted as proof of equivalent diagnostic performance.

### 3.4 Model Interpretation Identifies Recurrent Discriminative Spectral Regions

Feature-attribution analyses indicated that the supervised models relied on multiple distributed spectral regions rather than on a single dominant feature (Fig. 5). Although the precise feature rankings differed among logistic regression, random forest, and XGBoost, several chemical-shift intervals were consistently highlighted across model families and interpretation approaches.

**Figure 5.**
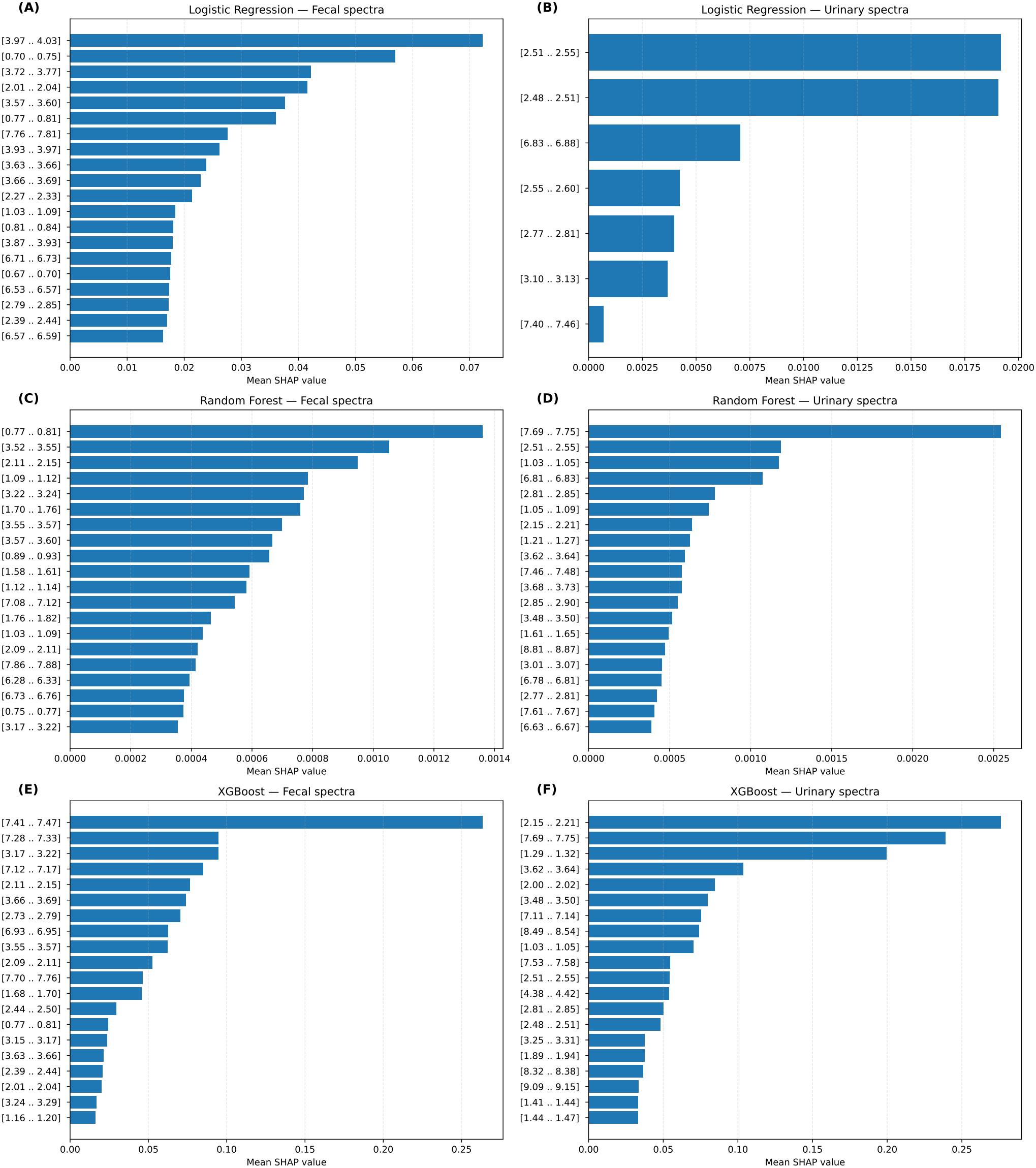
SHAP-based interpretation of the supervised classification models. The most influential spectral regions are shown for logistic regression applied to **(A)** fecal and **(B)** urinary spectra, random forest applied to **(C)** fecal and **(D)** urinary spectra, and XGBoost applied to **(E)** fecal and **(F)** urinary spectra. Features are ordered according to their mean SHAP values for the IBD-class output.

Seven feature rankings were considered for each sample type: SHAP-based rankings for logistic regression, random forest, and XGBoost; logistic-regression coefficient magnitude; random-forest impurity importance; and XGBoost importance based on gain and frequency. SHAP features were ranked according to their mean absolute SHAP values for the IBD-class output, with IBD encoded as 1 and healthy control as 0. Signed SHAP values were subsequently used to determine whether individual feature contributions shifted predictions toward IBD or healthy control. For logistic regression, coefficient direction was interpreted together with the corresponding SHAP results. Random-forest impurity importance and XGBoost gain and frequency were treated exclusively as unsigned measures of feature relevance.

The complete analysis identified 20 fecal and 20 urinary regions appearing among the 20 highest-ranked features in at least three of the seven rankings (Tables S.10 and S.11). To obtain a more stringent set for the principal interpretation, Table 2 retains regions identified by at least five of the seven rankings and supported by at least two different model families.

**Table 2.** Principal candidate spectral regions identified by the supervised-model interpretation analyses. Regions were retained when they appeared among the 20 highest-ranked features in at least five of the seven feature rankings and were supported by at least two model families. The seven rankings comprised SHAP values for logistic regression, random forest, and XGBoost; logistic-regression coefficients; random-forest impurity importance; and XGBoost importance based on gain and frequency. These regions represent preliminary discriminative features and not validated biomarkers.

| **Sample type** | **Chemical-shift interval (ppm)** |
|---|---|
| Fecal | 0.77–0.81 |
| Fecal | 2.09–2.11 |
| Fecal | 2.11–2.15 |
| Fecal | 3.17–3.22 |
| Fecal | 3.55–3.57 |
| Fecal | 3.63–3.66 |
| Urinary | 2.15–2.21 |
| Urinary | 2.48–2.51 |
| Urinary | 2.51–2.55 |
| Urinary | 2.81–2.85 |

For fecal spectra, the strongest consensus was observed for the 0.77–0.81 ppm interval, which was supported by six of the seven rankings. Recurrent contributions were also identified within the 2.09–2.15, 3.17–3.22, 3.55–3.57, and 3.63– 3.66 ppm intervals. The complete feature list additionally contained several intervals within the broader downfield region between 6.93 and 7.76 ppm, including the 7.70–7.76 ppm interval located within the region highlighted during the initial group-level spectral comparison.

For urinary spectra, the 2.51–2.55 ppm interval showed the strongest agreement and was identified by all seven rankings. Additional consensus regions were observed at 2.15–2.21, 2.48–2.51, and 2.81–2.85 ppm, each of which was supported by five rankings. The recurrence of these intervals across different model families suggests that their relevance was not restricted to a single classification algorithm.

These intervals should nevertheless be regarded as candidate discriminative regions rather than as validated biomarkers. No metabolite assignments were performed, and the observed associations were not evaluated in an independent cohort.

### 3.5 Reconstruction-Based Models Detect IBD-Associated Spectral Deviations

Reconstruction-based neural networks were evaluated as anomaly detectors trained using healthy-control spectra. The models are represented on (Fig. 1). Under the current evaluation design, performance represents the proportion of IBD spectra exceeding the reconstruction-error threshold. It is therefore reported as the IBD detection rate rather than as classification accuracy.

The fully connected autoencoder (Fig. 1A) identified 108 of 127 fecal IBD spectra and 112 of 127 urinary IBD spectra, corresponding to detection rates of 85.0% and 88.2%, respectively (Table 3). The one-dimensional convolutional autoencoder (Fig. 1B) identified 115 of 127 fecal IBD spectra and 122 of 127 urinary IBD spectra, increasing the corresponding detection rates to 90.6% and 96.1%. Thus, the incorporation of local relationships between neighboring spectral bins was associated with higher detection rates than those obtained using the fully connected architecture.

**Table 3.** Performance of the reconstruction-based neural networks. The number of detected IBD spectra and the corresponding IBD detection rate are reported for each architecture and sample type. The detection rate represents the proportion of IBD spectra with a reconstruction error exceeding the threshold calculated from the available healthy-control spectra. Because the evaluation set contained only IBD spectra, this quantity should not be interpreted as overall classification accuracy.

| **Architecture** | **Sample type** | **IBD detected** | **Detection rate** | **Training MSE** | **Validation MSE** |
|---|---|---|---|---|---|
| Fully connected autoencoder | Fecal | 108/127 | 0.850 | 0.012 | 0.032 |
| Fully connected autoencoder | Urinary | 112/127 | 0.882 | 0.011 | 0.025 |
| One-dimensional convolutional autoencoder | Fecal | 115/127 | 0.906 | 0.002 | 0.002 |
| One-dimensional convolutional autoencoder | Urinary | 122/127 | 0.961 | 0.0004 | 0.0003 |
| Multiscale hybrid convolutional autoencoder | Fecal | 123/127 | 0.969 | 0.002 | 0.024 |
| Multiscale hybrid convolutional autoencoder | Urinary | 126/127 | 0.992 | 0.005 | 0.025 |

The multiscale hybrid convolutional autoencoder (Fig. 1C) produced the highest detection rates, identifying 123 of 127 fecal IBD spectra and 126 of 127 urinary IBD spectra. These values correspond to detection rates of 96.9% and 99.2%, respectively (Fig. S.12A). Across the architectures examined, the incorporation of convolutional processing and multiscale spectral information was therefore associated with progressively higher IBD detection rates in both sample types.

The one-dimensional convolutional autoencoder showed closely comparable training and validation reconstruction losses for both datasets. By contrast, the fully connected autoencoder exhibited higher validation than training losses, particularly for the fecal dataset. The multiscale hybrid model showed a more pronounced training–validation difference, with validation loss exceeding training loss for both fecal and urinary spectra (Fig. S.12B,C). This generalization gap may indicate overfitting or differences between the training and validation control subsets.

These findings should be interpreted as proof-of-concept results within the present datasets. The anomaly threshold was calculated from the reconstruction errors of all available healthy-control spectra, including those used for validation, while the evaluation set contained only IBD spectra. Consequently, the present analysis does not provide an independent estimate of the false-positive rate or specificity among previously unseen healthy controls and cannot establish overall diagnostic accuracy.

### 3.6 Latent Representations Capture Disease-Related Spectral Organization

To examine the internal organization of the representations generated by the multiscale hybrid convolutional autoencoder, the latent features were projected using PCA (Fig. 7). PCA was fitted separately to the complete set of fecal and urinary latent representations produced by the corresponding models.

**Figure 6.**
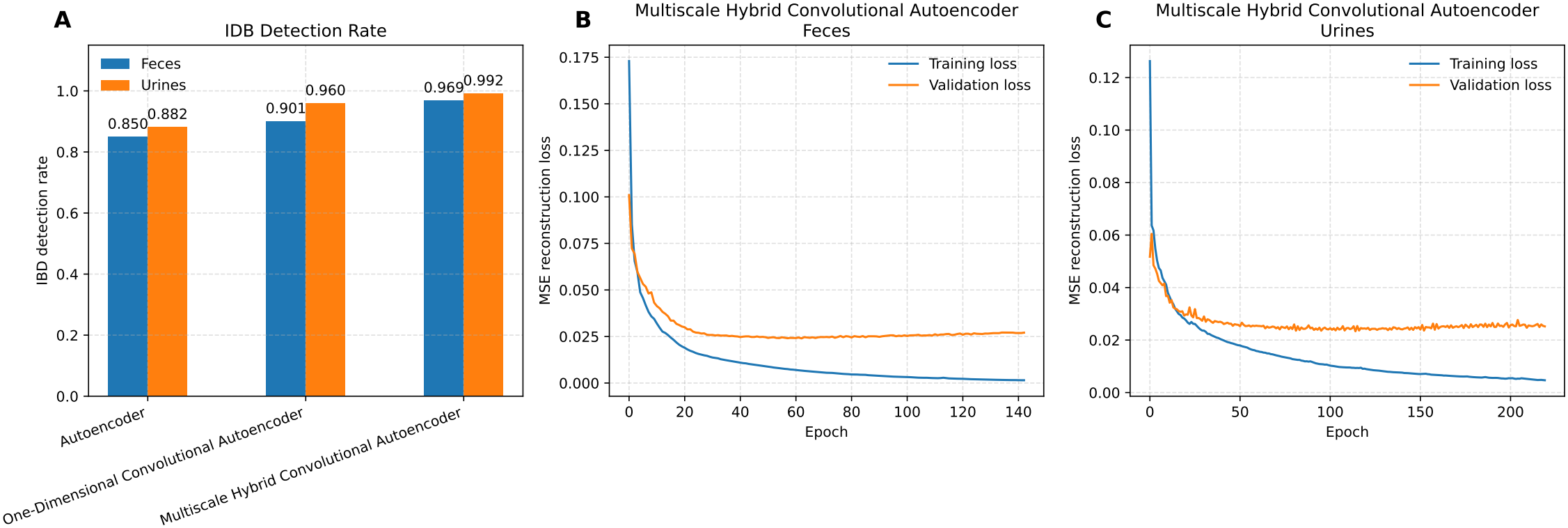
Performance of the reconstruction-based neural networks. **(A)** IBD detection rates obtained using the fully connected, one-dimensional convolutional, and multiscale hybrid convolutional autoencoders for fecal and urinary spectra. Exact detection rates and the corresponding numbers of detected IBD spectra are reported. Training and validation reconstruction losses are shown for the selected multiscale hybrid models applied to **(B)** fecal and **(C)** urinary spectra.

**Figure 7.**
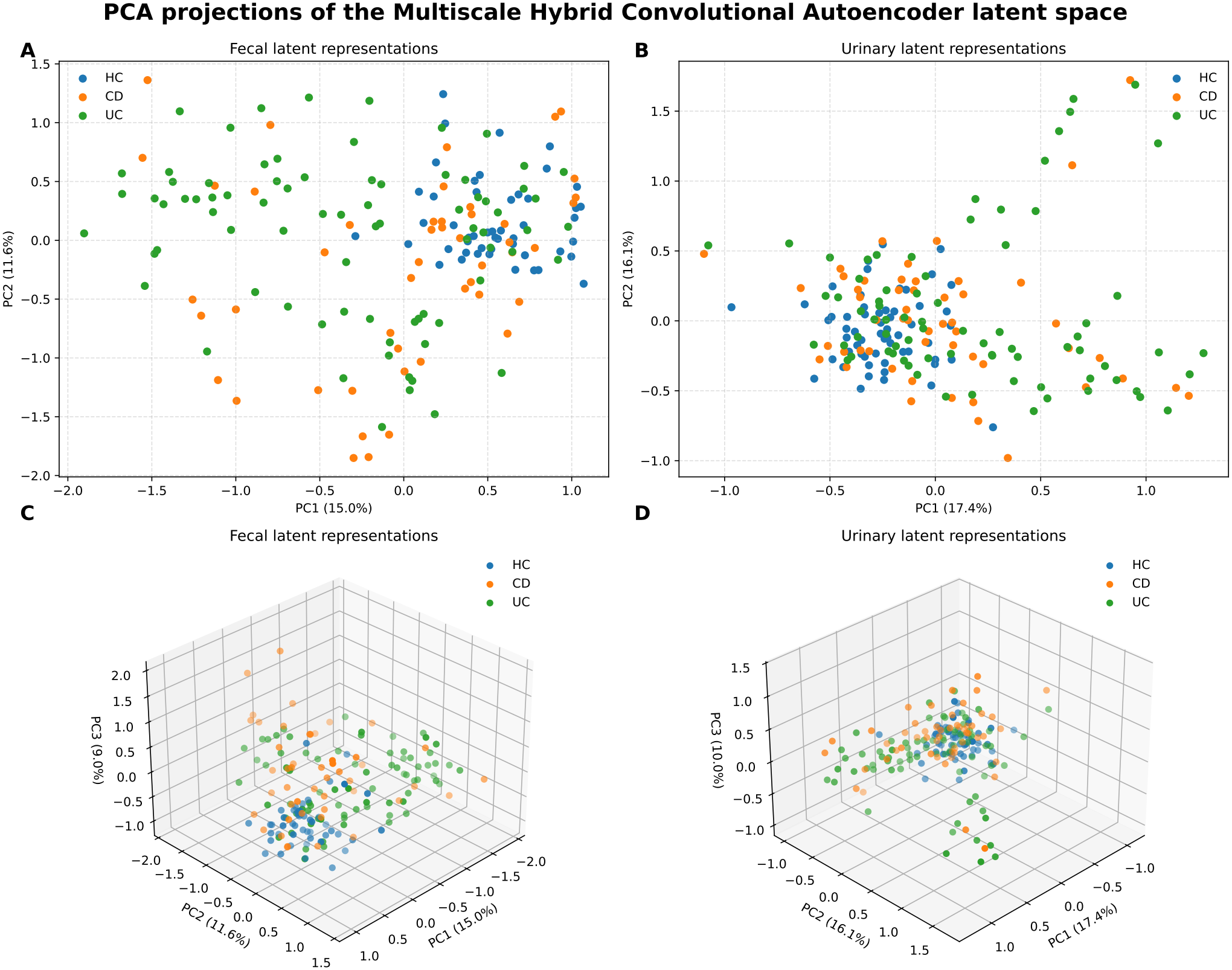
Principal component projections of the latent representations generated by the multiscale hybrid convolutional autoencoder. PCA was fitted separately to the complete sets of fecal and urinary latent representations. Two-dimensional projections are shown for **(A)** fecal and **(B)** urinary spectra, while the corresponding three-dimensional projections are shown in **(C)** and **(D)**, respectively. Points represent healthy controls (HC), patients with Crohn’s disease (CD), and patients with ulcerative colitis (UC). The projections were used for exploratory visualization and not for model training, performance evaluation, or subtype classification.

For fecal spectra, healthy-control samples occupied a relatively compact region of the two-dimensional projection, whereas IBD samples were distributed over a broader area (Fig. 7A). Partial overlap remained between the groups, indicating that the latent representation did not produce complete separation. The corresponding three-dimensional projection showed a similar organization, with healthy controls concentrated within a more restricted region and IBD samples displaying greater dispersion (Fig. 7C).

The urinary latent space showed a comparable pattern. Healthy-control spectra formed a relatively compact group, while spectra from patients with Crohn’s disease and ulcerative colitis were more widely distributed in both the two- and three-dimensional projections (Fig. 7B,D). In the three-dimensional representation, Crohn’s disease and ulcerative colitis samples showed some differences in their distributions along the third principal component. However, substantial overlap remained, and no quantitative subtype-classification analysis was performed.

The latent representations therefore exhibited an organization associated with clinical-group status. However, because the autoencoders were trained exclusively using healthy-control spectra, the relatively compact distribution of the controls and the greater dispersion of the IBD spectra are partly consistent with the anomaly-detection training objective. These projections should consequently be regarded as an exploratory visualization of the model’s internal representation rather than as independent validation of its detection performance.

Similarly, the apparent organization of Crohn’s disease and ulcerative colitis samples does not demonstrate that the model can distinguish the two IBD subtypes. Establishing subtype discrimination would require a predefined classification analysis evaluated using held-out or cross-validated samples.

## 4. Discussion

### 4.1 Methodological Context and Previous IBD Metabolomics Studies

The contribution of this study is primarily methodological. We compared multivariate analysis with supervised classifiers applied to binned NMR spectral intensities and investigated reconstruction networks trained exclusively on healthy-control spectra, including convolutional and multiscale architectures. The results indicate that these spectral representations contain useful multivariate information even when descriptive summaries and unsupervised clusters show substantial overlap. Reconstruction networks offer a complementary anomaly-detection approach, although their evaluation is not directly comparable to supervised classification. The recurrent spectral intervals identified through attribution analyses remain candidate discriminative features rather than chemically identified or externally validated biomarkers.

Previous studies have demonstrated the potential of metabolomics to distinguish IBD-associated profiles from those of healthy controls, but biological matrices, analytical platforms, prediction targets, and validation designs vary considerably. Stephens et al. demonstrated the potential of urinary NMR profiling while highlighting the influence of clinical confounding on apparent discrimination between IBD subtypes[15]. Broader reviews describe applications of NMR and mass spectrometry to metabolic phenotyping, disease course, and treatment response[14, 16].

Our findings also complement ML studies using conventional laboratory measurements. Kraszewski et al. reported high predictive performance using predefined blood, urine, and fecal parameters[13]. Here, binned NMR intensities allow classification based on patterns distributed across spectral regions without prior identification or quantification of individual metabolites. Lei et al. instead combined targeted ultra-high-performance liquid chromatography–tandem mass spectrometry (UHPLC-MS/MS) quantification of 49 urinary metabolites with multiple classifiers and SHAP-based interpretation, reporting cross-validated AUC values of 0.84 for UC versus healthy controls and 0.93 for CD versus healthy controls[17]. Differences in study populations, classification targets, input features, analytical platforms, and validation procedures preclude direct performance comparisons with our study.

Other studies have used different data sources and prediction tasks. Pei et al. compared four ML approaches, including a multilayer perceptron, using routine peripheral blood parameters to distinguish IBD patients from healthy controls, differentiate CD from UC, and assess disease activity[37]. Kim et al. used fecal microbiome profiles with sparse partial least squares discriminant analysis, reporting test-set AUC values of 0.992 for IBD versus healthy controls and 0.988 for CD versus UC[38].

Mossotto et al. combined multivariate statistical analysis and ML to investigate plasma NMR profiles from pediatric patients with CD. Their metabolomic signature correlated with C-reactive protein levels (*R*^2^ = 0.62), while the ML approach achieved a mean F1-score of 0.78 ± 0.05 and a balanced accuracy of 0.82 ± 0.04[39]. Their focus was inflammatory status in established CD, whereas our study evaluates discrimination between IBD patients and healthy controls.

### 4.2 Interpretation of Predictive Performance

XGBoost achieved the highest overall performance among the conventional classifiers, with cross-validated accuracies of 0.863 and 0.859 and AUC values of 0.902 and 0.908 for fecal and urinary spectra, respectively. Feature-importance and SHAP analyses identified recurrent discriminative regions, with the strongest agreement at 0.77–0.81 ppm in fecal spectra and 2.51–2.55 ppm in urinary spectra. These regions require metabolite assignment and independent validation before they can be interpreted as biomarkers.

Reconstruction-based models detected deviations from healthy-control spectral patterns. IBD detection rates for fecal and urinary spectra were 85.0% and 88.2% with the fully connected autoencoder, 90.6% and 96.1% with the one-dimensional convolutional autoencoder, and 96.9% and 99.2% with the multiscale hybrid convolutional autoencoder. These values are detection rates within the present evaluation design, rather than diagnostic accuracies. Independent healthy-control samples were not included in the evaluation, leaving specificity and the false-positive rate unknown. The results therefore do not establish superiority over supervised classifiers. The hybrid model’s latent representations showed exploratory organization associated with clinical-group status, but did not establish reliable discrimination between CD and UC.

### 4.3 Urinary Sampling and Translational Potential

Urinary NMR spectra yielded supervised discrimination numerically similar to that obtained with fecal spectra, supporting further investigation of urine as an accessible sampling matrix. However, numerical similarity does not establish equivalence between the two matrices. Urine collection is non-invasive and may be more convenient than fecal collection for repeated or large-scale sampling. Combining this matrix with NMR spectral fingerprinting could support future screening workflows, although NMR instrumentation, sample handling, and spectral preprocessing remain necessary. Patient preference, cost, throughput, and operational feasibility were not assessed here.

### 4.4 Limitations and Future Validation

The principal limitations are the relatively small single-cohort datasets, the absence of external validation, and the lack of an independent estimate of false-positive classifications by reconstruction-based models. Future studies should include larger, clinically diverse cohorts, participant-level separation of training and evaluation data, nested model selection, and independent testing that includes both healthy controls and IBD patients. Prospective evaluation against non-IBD symptomatic comparators, such as irritable bowel syndrome, is also needed to assess clinical triage performance.

Standardized sample collection, NMR acquisition, spectral processing, and binning will be essential. Potential confounders, including age, sex, diet, medication, disease activity, and sample-handling conditions, should be recorded and incorporated into the analysis.

## 5. Conclusions

This study provides proof-of-concept evidence that ML can extract information associated with IBD from fecal and urinary NMR spectral fingerprints, despite substantial overlap in descriptive analyzes and unsupervised clusters. Supervised classifiers and reconstruction-based networks offer complementary approaches, although the latter require evaluation on independent healthy-control samples to establish specificity. The potentially easier collection and handling of urine, together with the higher urinary IBD detection rates observed across the autoencoder models, support prioritizing urinary NMR profiles in future studies aimed at developing a non-invasive diagnostic test. Larger, independent, and prospective studies are required to determine whether these approaches can complement clinical assessment and help prioritize patients for further diagnostic investigation.

## Supporting information

TRIPOD-AI-checklist

## Data Availability

All data produced in the present study are available upon reasonable request to the authors

## 6. Acknowledgments

We thank Prof. Paolo Usai for his contribution to generating the data used to develop the machine learning prediction models. All data produced in the present study are available upon reasonable request to the authors.

## S. Supplementary Information

**Table S.1.** Best Hyperparameters for each models, Logistic Regression.

| **Sample type** | **C** | **Penalty** | **l1 ratio** |
|---|---|---|---|
| Fecal | 1.0 | l2 | – |
| Urinary | 0.1 | elastic net | 0.75 |

**Table S.2.** Best Hyperparameters for each models, Random Forest.

| **Sample** | **# of Estimators** | **Max depth of trees** | **Min samples split** | **Min samples leaf** | **Max features for split** | **Criterion** |
|---|---|---|---|---|---|---|
| Fecal | 300 | Not fixed | 10 | 3 | root square | entropy |
| Urinary | 100 | 5 | 2 | 1 | root square | entropy |

**Table S.3.** Best Hyperparameters for each models, XGBoost.

| **Sample** | **# of Estimators** | **Max depth of trees** | **Learning rate** | **Class weigth parameter** | *α* | *λ* | *γ* |
|---|---|---|---|---|---|---|---|
| Fecal | 500 | 4 | 0.1 | 0.386 | 0.1 | 10 | 0.1 |
| Urinary | 500 | 4 | 1 | 0.457 | 0.1 | 1.0 | 0.1 |

**Figure S1.**
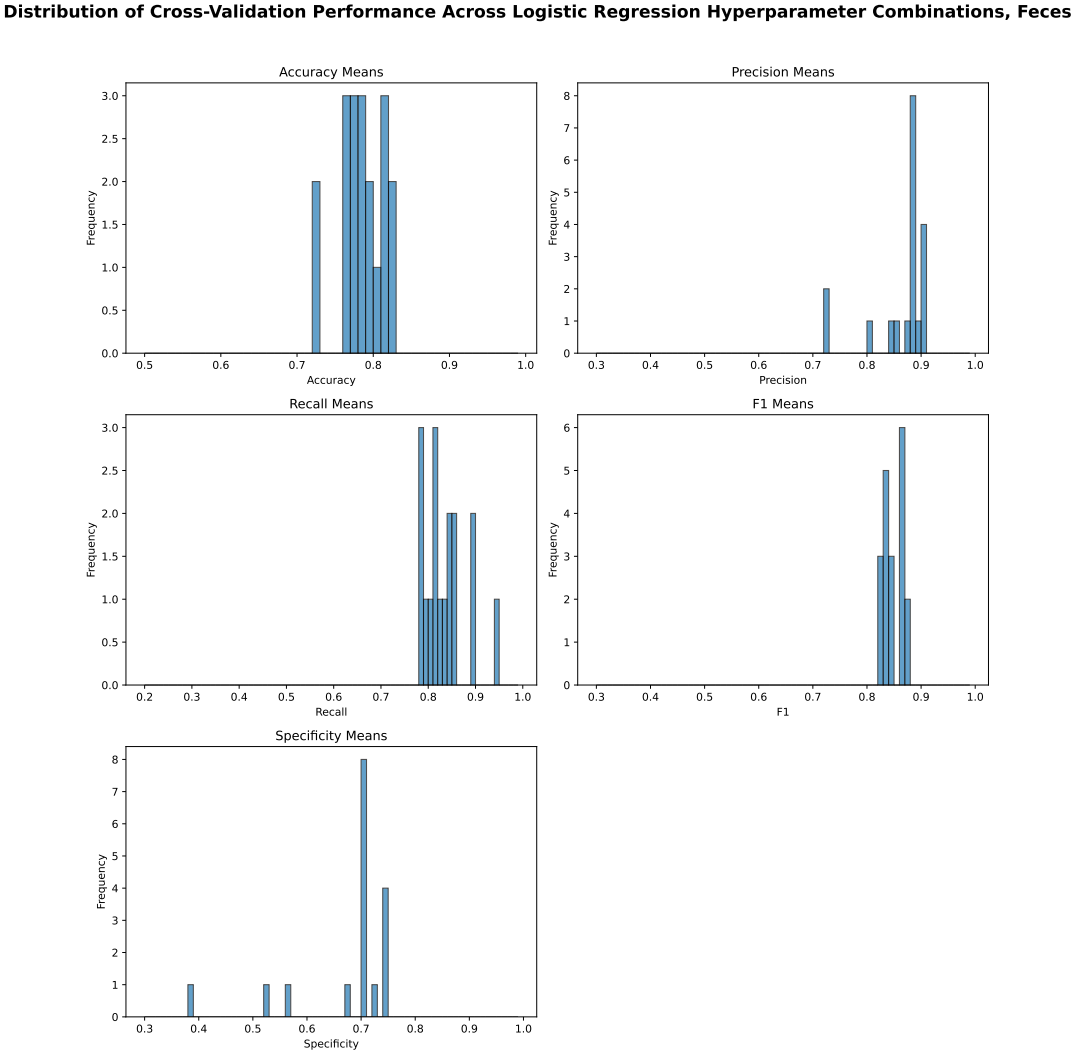
Histograms with performance metrics (accuracy, precision, recall, F1-score, specificity) for Logistic Regression with grid search on feces dataset.

**Figure S2.**
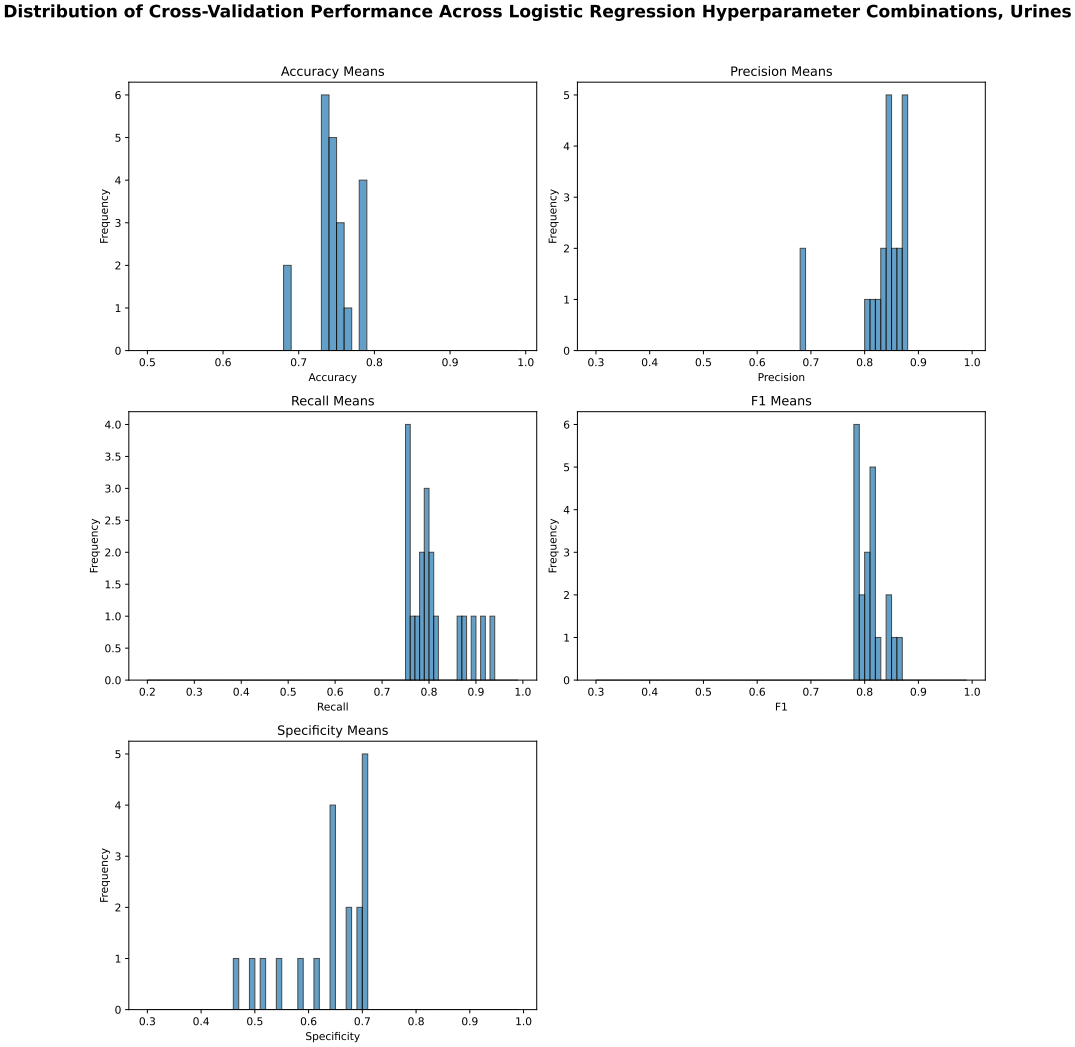
Histograms with performance metrics (accuracy, precision, recall, F1-score, specificity) for Logistic Regression with grid search on feces dataset.

**Figure S3.**
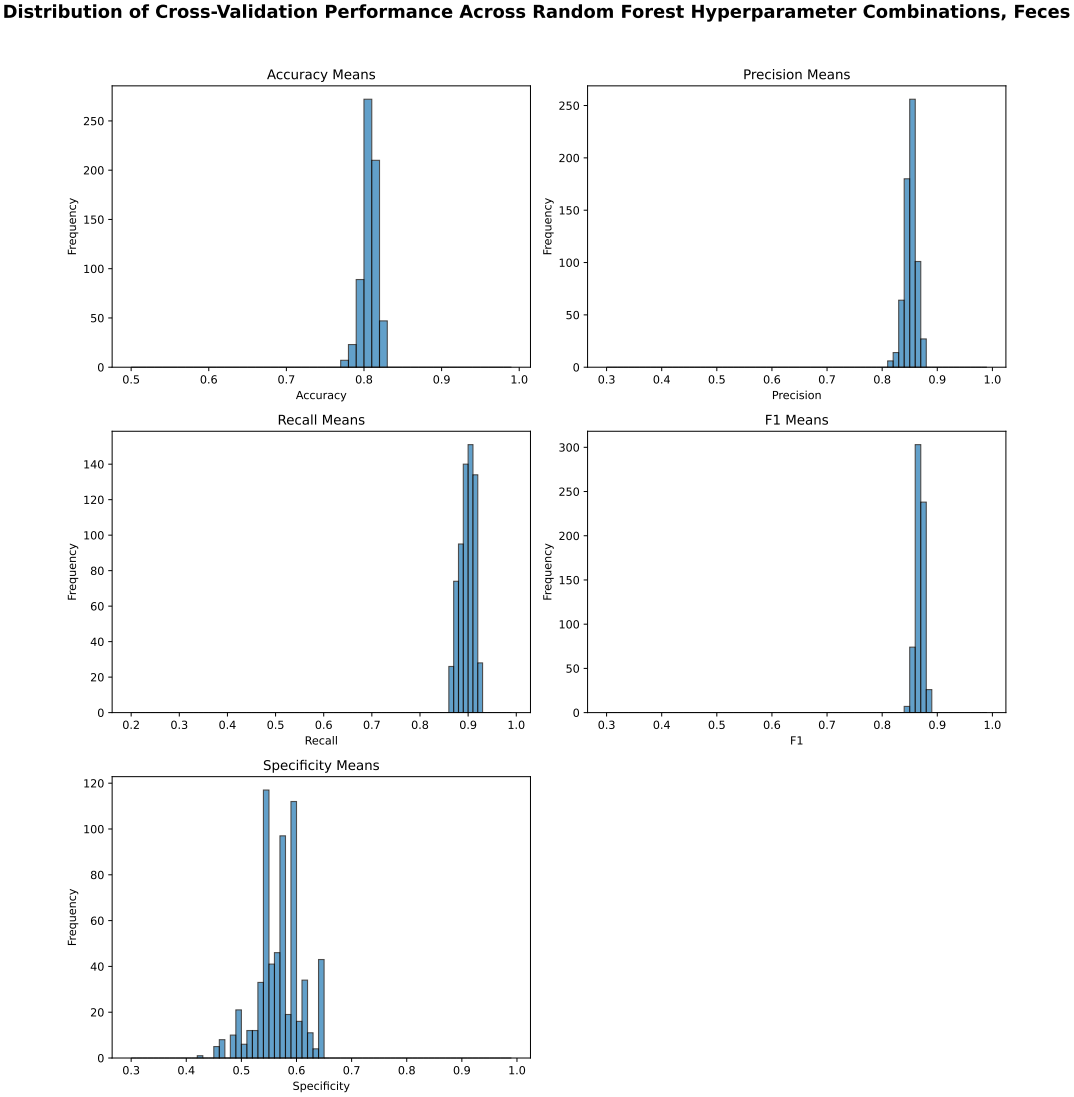
Histograms with performance metrics (accuracy, precision, recall, F1-score, specificity) for Random Forest with grid search on feces dataset.

**Figure S4.**
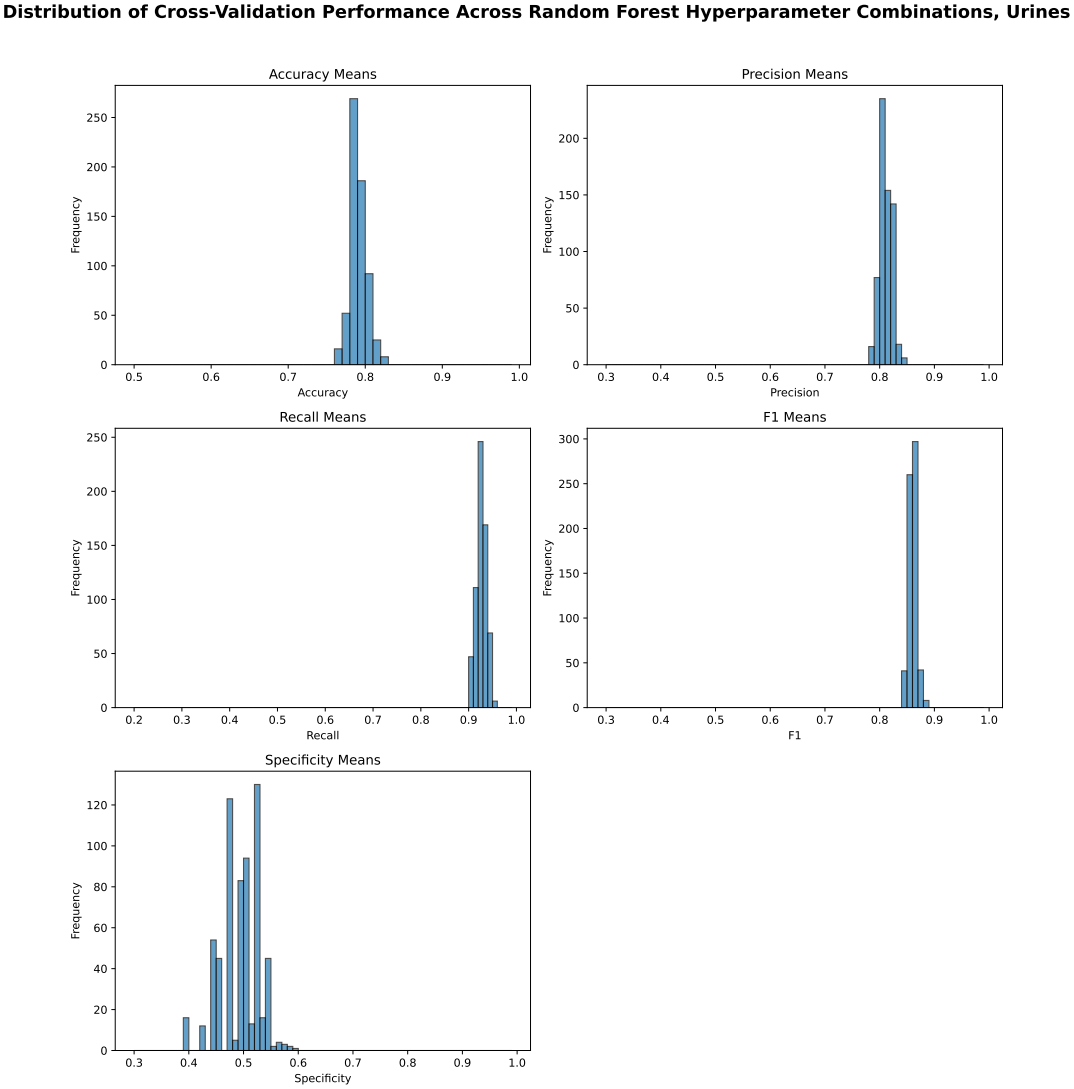
Histograms with performance metrics (accuracy, precision, recall, F1-score, specificity) for Random Forest with grid search on urines dataset.

**Figure S5.**
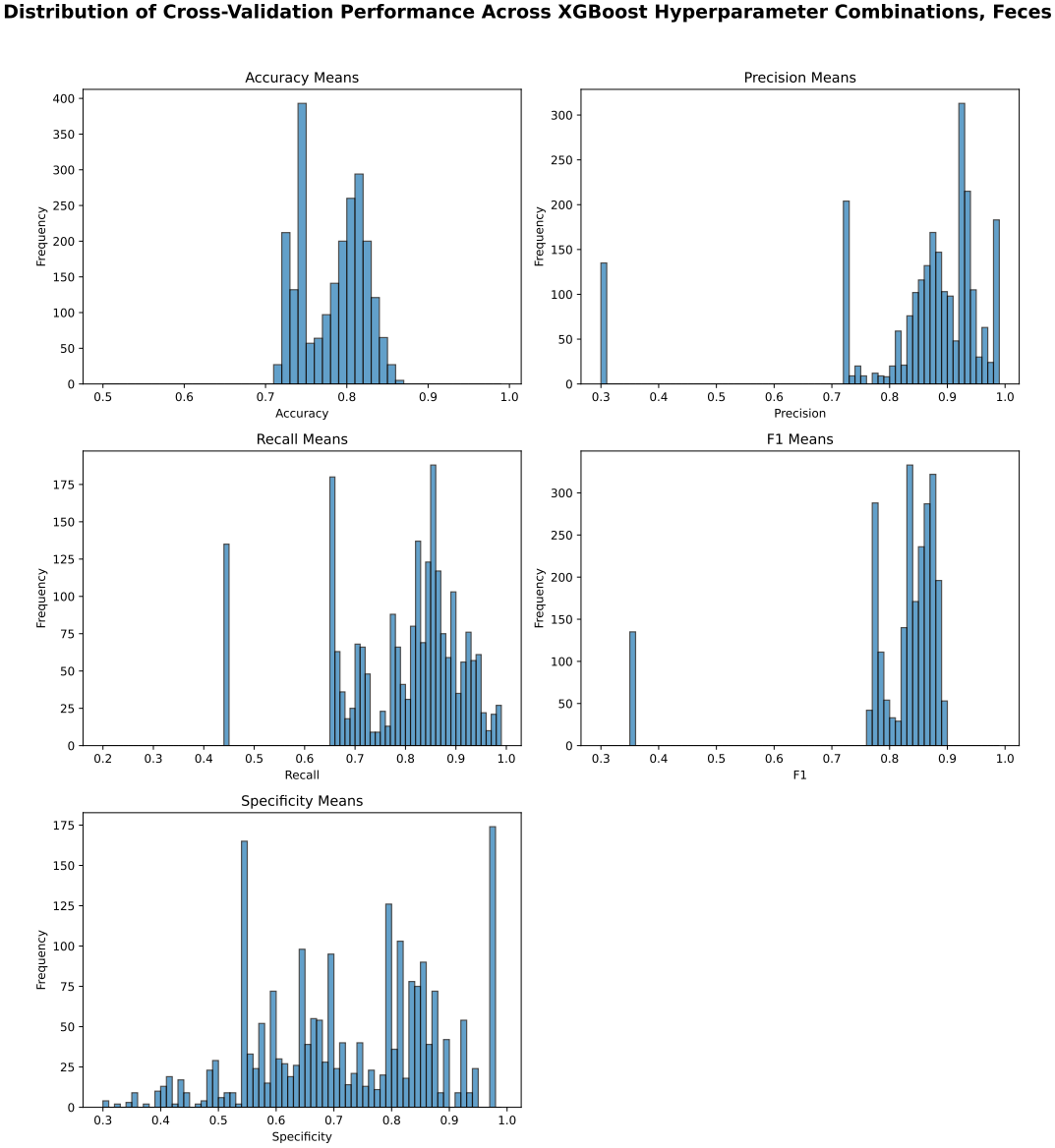
Histograms with performance metrics (accuracy, precision, recall, F1-score, specificity) for XGBoost with grid search on feces dataset.

**Figure S6.**
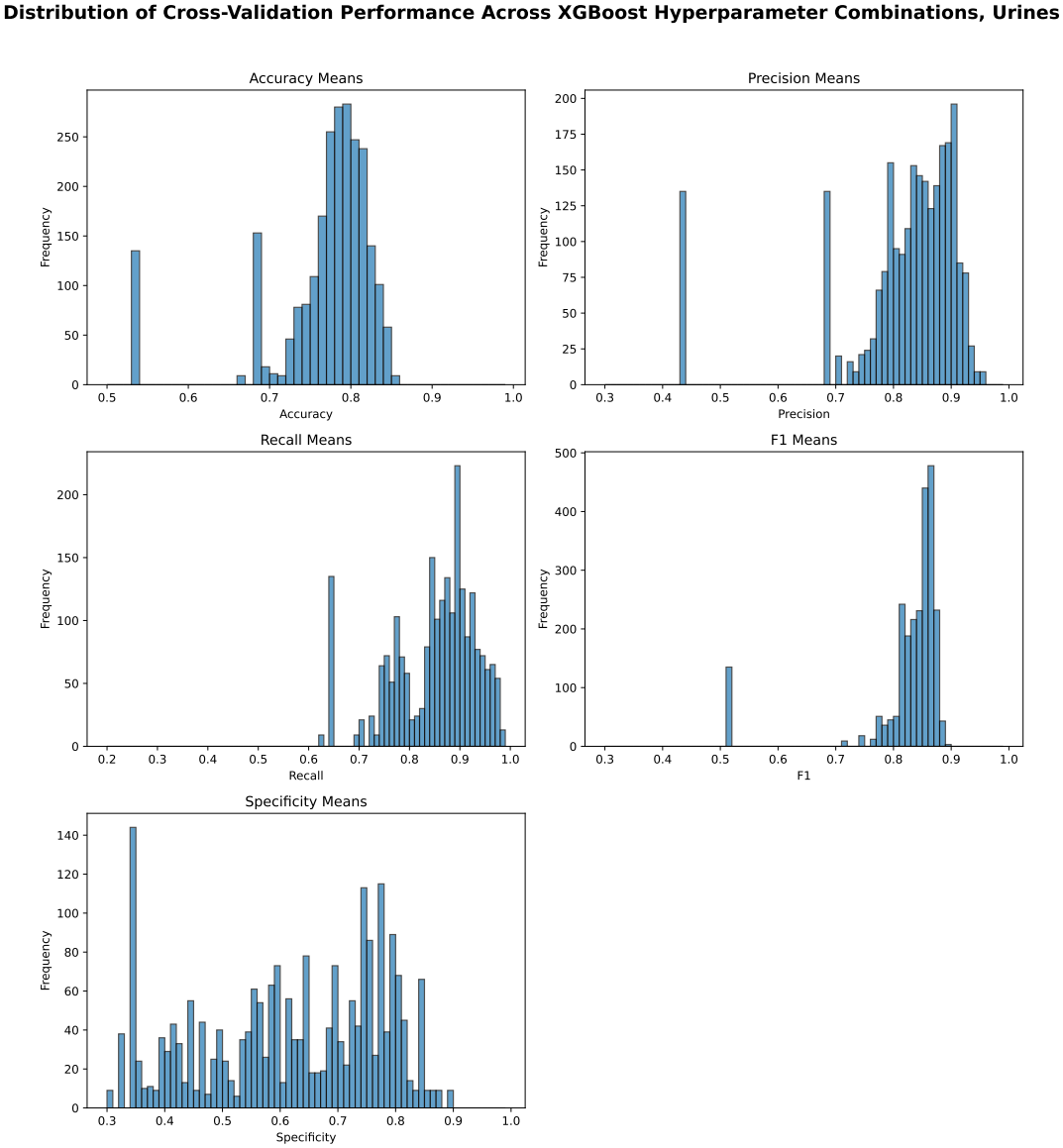
Histograms with performance metrics (accuracy, precision, recall, F1-score, specificity) for XGBoost with grid search on urines dataset.

**Figure S7.**
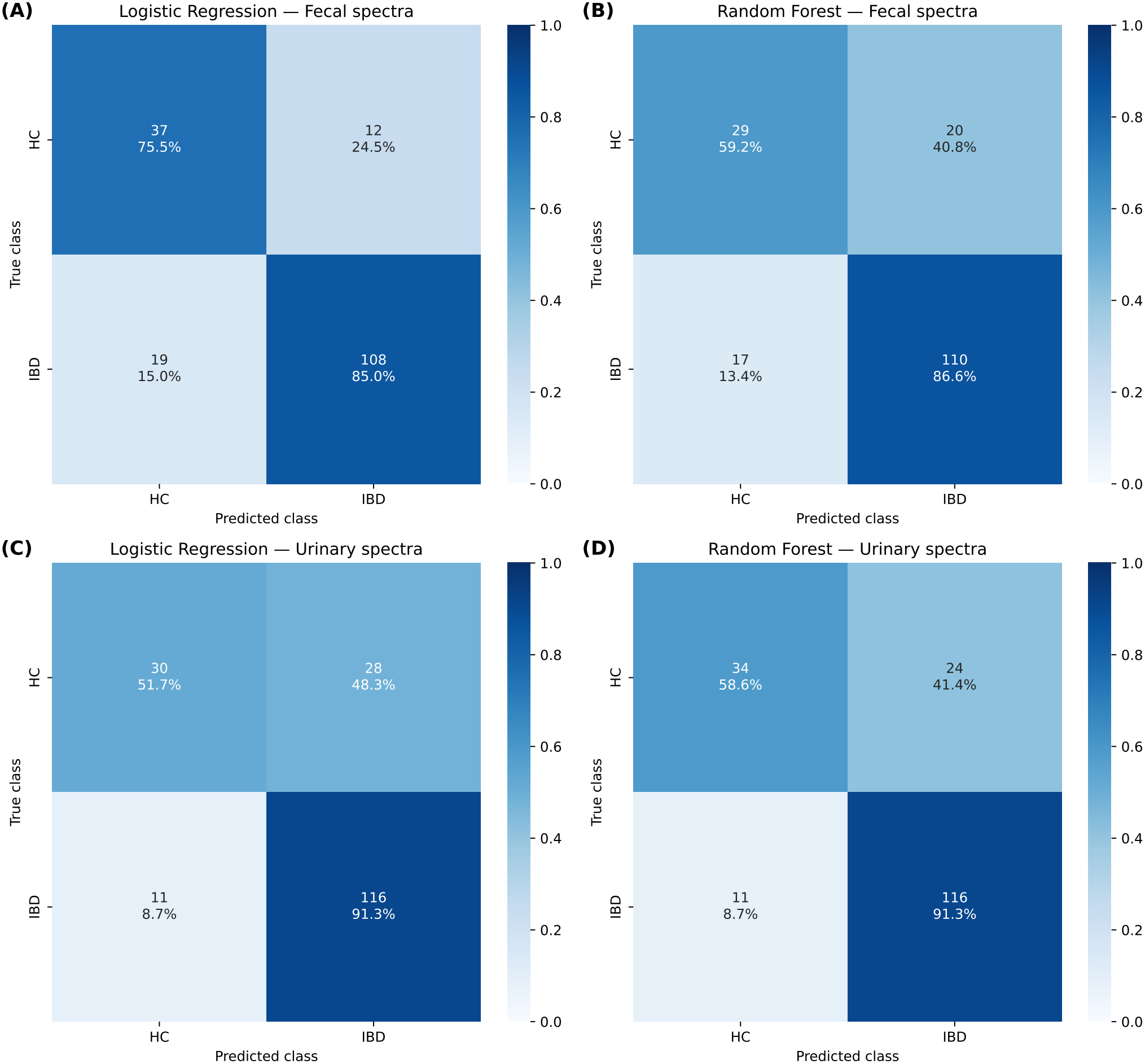
Confusion matrices of best modes: **(A)** fecal and **(B)** urinary spectra for logistic regression; **(C)** fecal and **(D)** for Random Forest. Inside each square, the percentage of the true class of the dataset that belongs to it.

**Figure S8.**
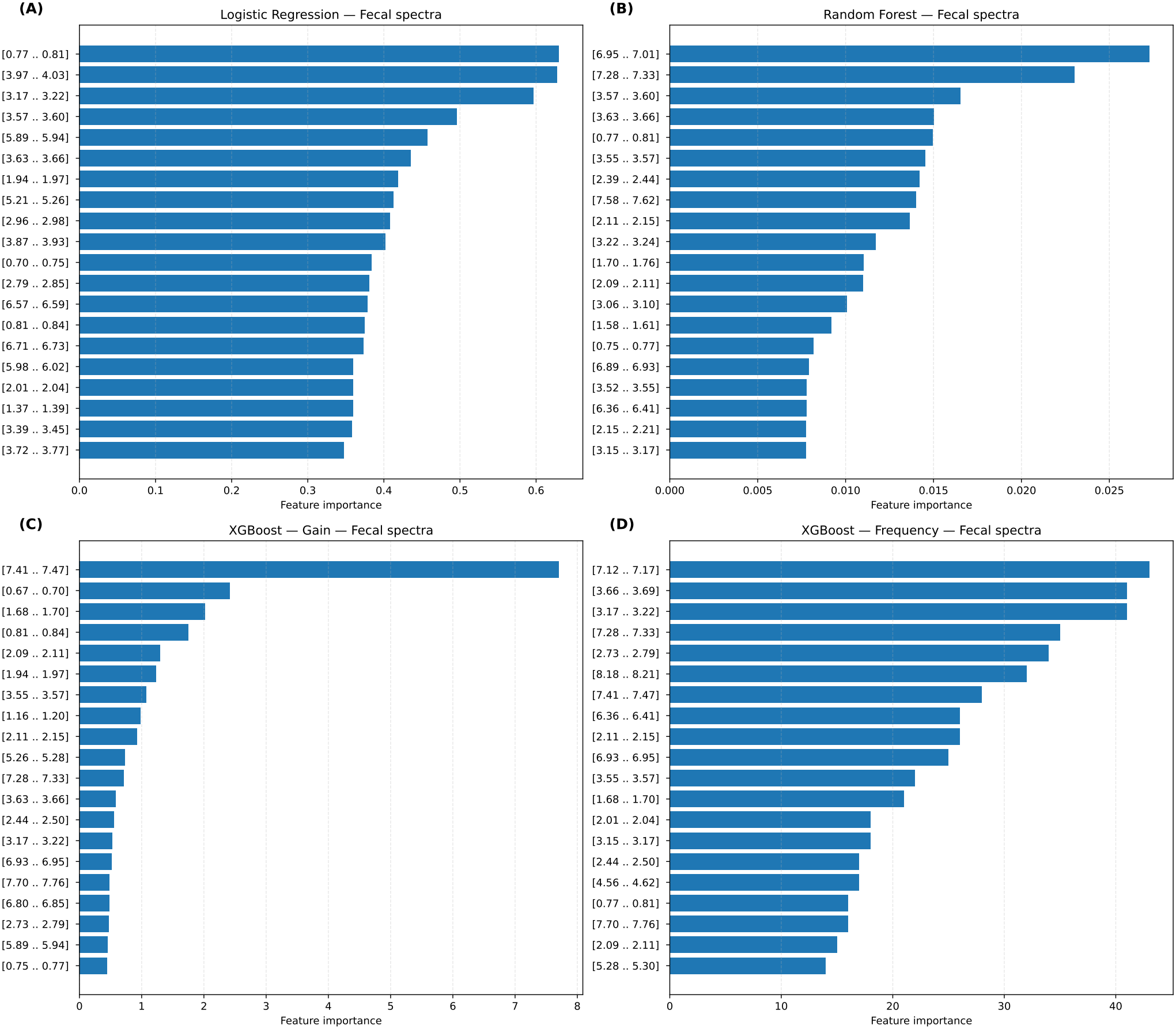
Feature importances for Feces dataset calculated with **(A)** Logistic Regression coefficients **(B)** Random forest importance, **(C)** XGBoost Gain, **(D)** XGBoost frequency. Features here are ranked according to their weights and only features that move the prevision in IBD class, defined by SHAP values, were taken.

**Figure S9.**
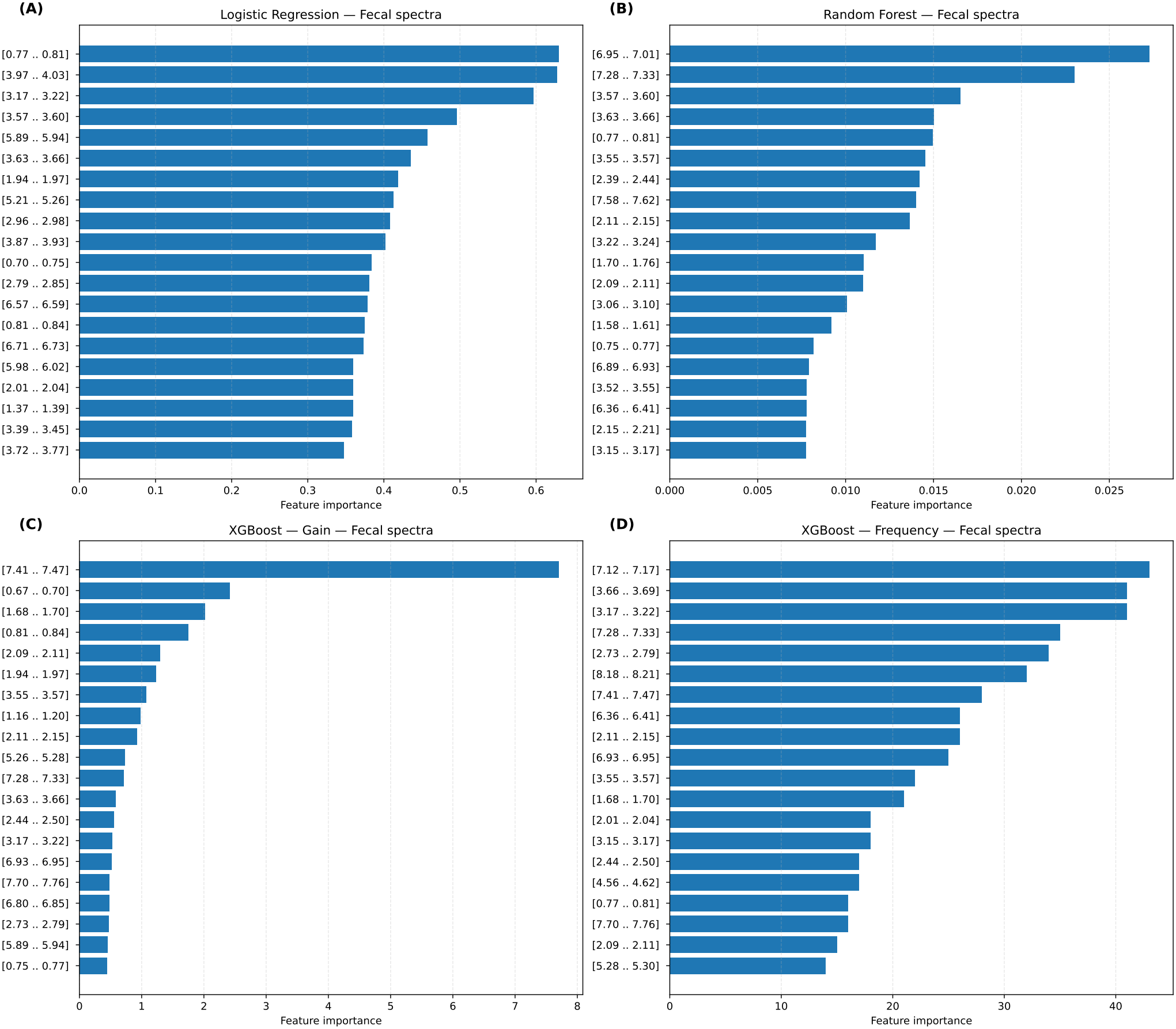
Feature importances for Feces dataset calculated with **(A)** Logistic Regression coefficients **(B)** Random forest importance, **(C)** XGBoost Gain, **(D)** XGBoost frequency. Features here are ranked according to their weights and only features that move the prevision in IBD class, defined by SHAP values, were taken.

**Figure S10.**
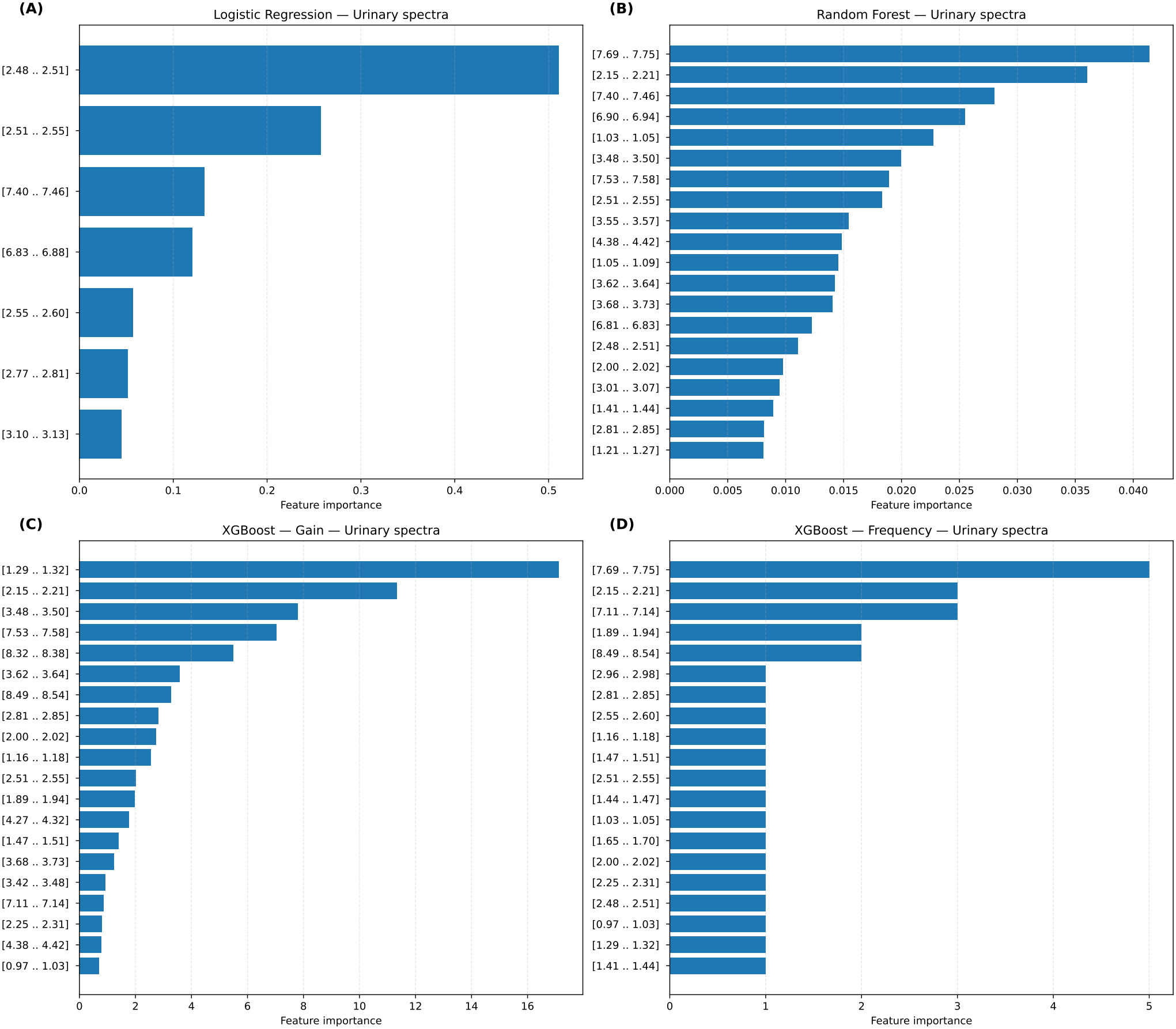
Feature importances for Urines dataset calculated with **(A)** Logistic Regression coefficients **(B)** Random forest importance, **(C)** XGBoost Gain, **(D)** XGBoost frequency. Features here are ranked according to their weights and only features that move the prevision in IBD class, defined by SHAP values, were taken. Notice that **(A)** has few features because it has few features that push data in positive class.

**Figure S11.**
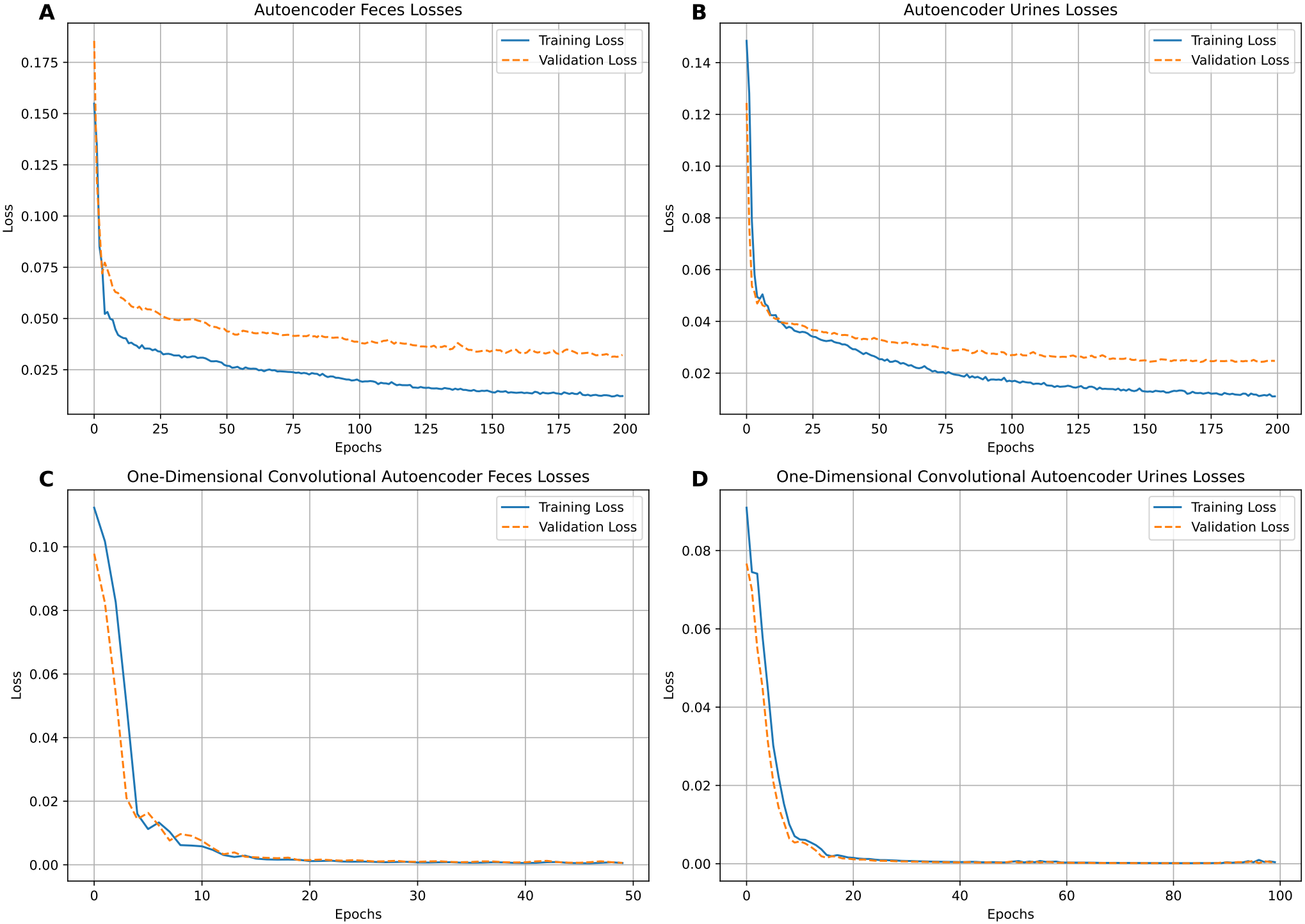
Training and Validation losses of **(A)** Autoencoder trained on fecal dataset, **(B)** trained on urinary dataset, **(C)** One-Dimensional Convolutional Autoencoder trained on fecal dataset, **(D)** trained on urinary dataset.

**Figure S12.**
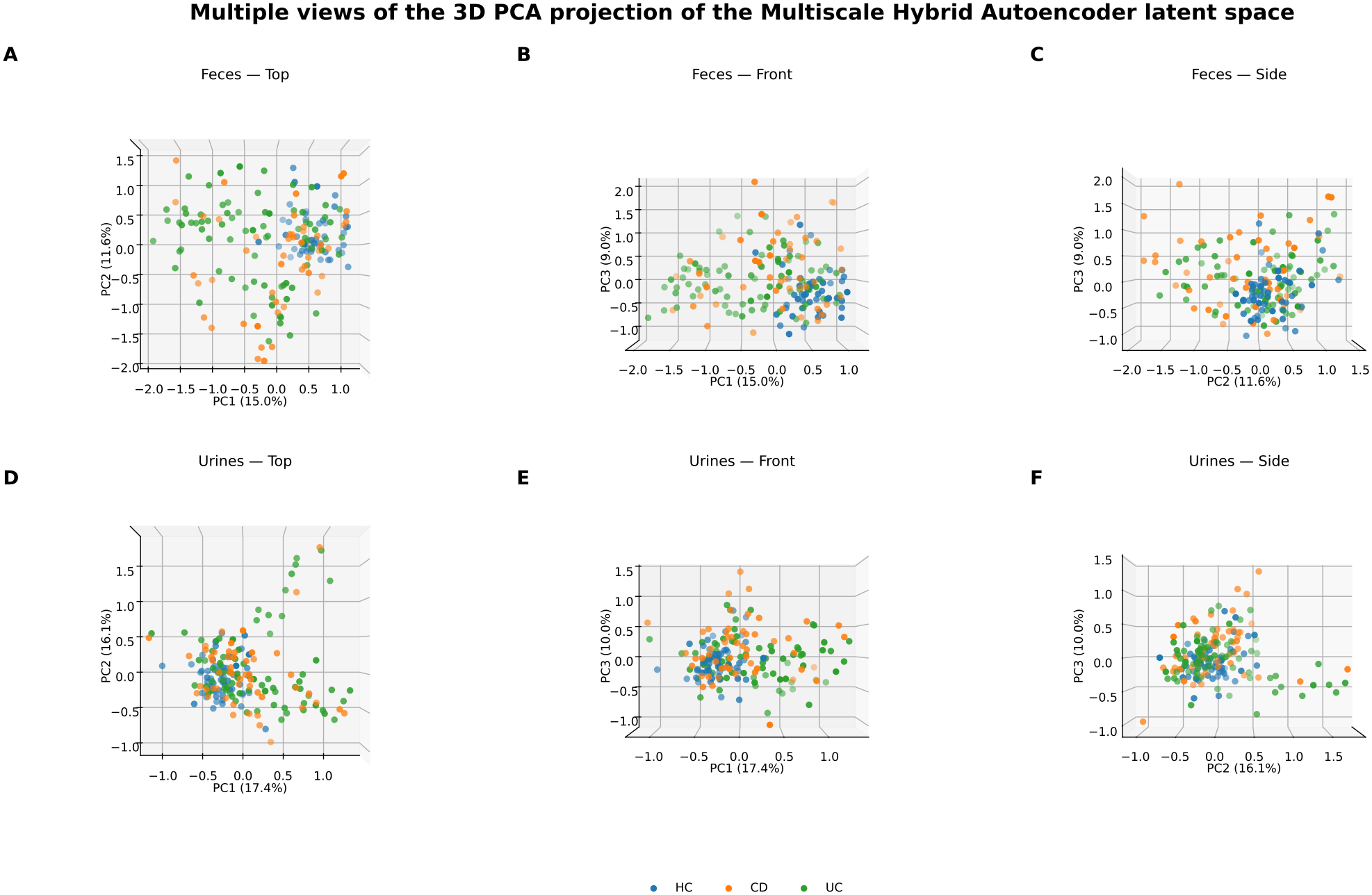
Principal component three-dimensional projections of the latent representations generated by the multiscale hybrid convolutional autoencoder. In particular for Fecal model **(A)** top, **(B)** front, **(C)** side and for Urinary model **(D)** top, **(E)** front, **(F)** side. Points represent healthy controls (HC), patients with Crohn’s disease (CD), and patients with ulcerative colitis (UC). The projections were used for exploratory visualization and not for model training or subtype classification.

**Table S.4.**
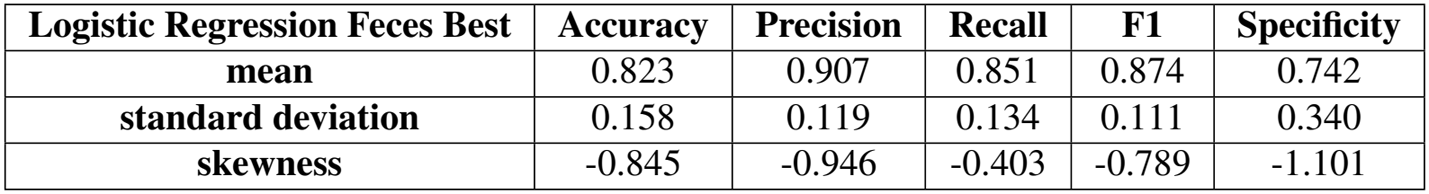
Metrics of the best model with Logistic Regression, Feces.

| **Logistic Regression Feces Best** | **Accuracy** | **Precision** | **Recall** | **F1** | **Specificity** |
|---|---|---|---|---|---|
| **mean** | 0.823 | 0.907 | 0.851 | 0.874 | 0.742 |
| **standard deviation** | 0.158 | 0.119 | 0.134 | 0.111 | 0.340 |
| **skewness** | -0.845 | -0.946 | -0.403 | -0.789 | -1.101 |

**Table S.5.**
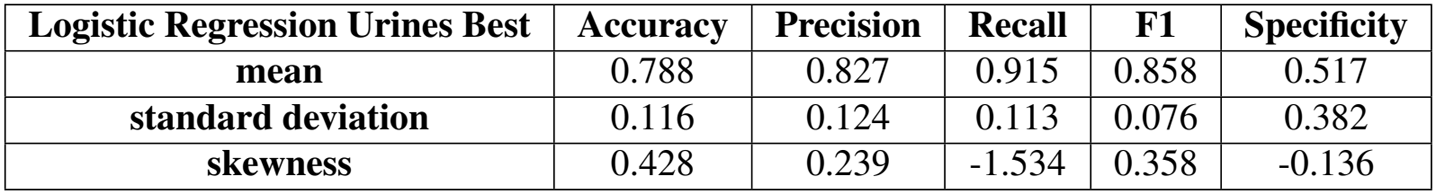
Metrics of the best model with Logistic Regression, Urines.

| **Logistic Regression Urines Best** | **Accuracy** | **Precision** | **Recall** | **F1** | **Specificity** |
|---|---|---|---|---|---|
| **mean** | 0.788 | 0.827 | 0.915 | 0.858 | 0.517 |
| **standard deviation** | 0.116 | 0.124 | 0.113 | 0.076 | 0.382 |
| **skewness** | 0.428 | 0.239 | -1.534 | 0.358 | -0.136 |

**Table S.6.** Metrics of the best model with Random Forest, Feces.

| **Random Forest Feces Best** | **Accuracy** | **Precision** | **Recall** | **F1** | **Specificity** |
|---|---|---|---|---|---|
| **mean** | 0.825 | 0.869 | 0.905 | 0.880 | 0.625 |
| **standard deviation** | 0.100 | 0.099 | 0.107 | 0.071 | 0.296 |
| **skewness** | 0.448 | 0.241 | -0.671 | 0.334 | -0.083 |

**Table S.7.** Metrics of the best model with Random Forest, Urines.

| **Random Forest Urines Best** | **Accuracy** | **Precision** | **Recall** | **F1** | **Specificity** |
|---|---|---|---|---|---|
| **mean** | 0.828 | 0.850 | 0.932 | 0.885 | 0.592 |
| **standard deviation** | 0.149 | 0.122 | 0.101 | 0.097 | 0.352 |
| **skewness** | -0.560 | -0.140 | -1.142 | -0.478 | -0.374 |

**Table S.8.** Metrics of the best model with XGBoost, feces.

| **XGBoost Feces Best** | **Accuracy** | **Precision** | **Recall** | **F1** | **Specificity** |
|---|---|---|---|---|---|
| **mean** | 0.863 | 0.954 | 0.860 | 0.897 | 0.867 |
| **standard deviation** | 0.137 | 0.087 | 0.151 | 0.107 | 0.268 |
| **skewness** | -0.968 | -1.711 | -0.999 | -1.029 | -2.212 |

**Table S.9.** Metrics of the best model with XGBoost, urines.

| **XGBoost Urines Best** | **Accuracy** | **Precision** | **Recall** | **F1** | **Specificity** |
|---|---|---|---|---|---|
| **mean** | 0.859 | 0.906 | 0.898 | 0.895 | 0.783 |
| **standard deviation** | 0.088 | 0.083 | 0.118 | 0.069 | 0.196 |
| **skewness** | 0.590 | 0.071 | -0.751 | 0.319 | -0.212 |

**Table S.10.** Complete set of fecal spectral regions identified among the 20 highest-ranked features by at least three of the seven feature rankings. The seven rankings comprised SHAP values for logistic regression, random forest, and XGBoost; logistic-regression coefficients; random-forest impurity importance; and XGBoost importance based on gain and frequency.

| **Chemical-shift interval (ppm)** | **Supporting model and interpretation** |
|---|---|
| 0.75–0.77 | Random-forest SHAP; random-forest impurity importance; XGBoost gain |
| 0.77–0.81 | Logistic-regression, random-forest, and XGBoost SHAP; logistic-regression coefficients; random-forest impurity importance; XGBoost frequency |
| 0.81–0.84 | Logistic-regression SHAP and coefficients; XGBoost gain |
| 1.68–1.70 | XGBoost SHAP, gain, and frequency |
| 2.01–2.04 | Logistic-regression and XGBoost SHAP; logistic-regression coefficients; XGBoost frequency |
| 2.09–2.11 | Random-forest and XGBoost SHAP; random-forest impurity importance; XGBoost gain and frequency |
| 2.11–2.15 | Random-forest and XGBoost SHAP; random-forest impurity importance; XGBoost gain and frequency |
| 2.39–2.44 | Logistic-regression and XGBoost SHAP; random-forest impurity importance |
| 2.44–2.50 | XGBoost SHAP; XGBoost gain and frequency |
| 2.73–2.79 | XGBoost SHAP; XGBoost gain and frequency |
| 3.15–3.17 | XGBoost SHAP; random-forest impurity importance; XGBoost frequency |
| 3.17–3.22 | Random-forest and XGBoost SHAP; logistic-regression coefficients; XGBoost gain and frequency |
| 3.55–3.57 | Random-forest and XGBoost SHAP; random-forest impurity importance; XGBoost gain and frequency |
| 3.57–3.60 | Logistic-regression and random-forest SHAP; logistic-regression coefficients; random-forest impurity importance |
| 3.63–3.66 | Logistic-regression and XGBoost SHAP; logistic-regression coefficients; random-forest impurity importance; XGBoost gain |
| 3.66–3.69 | Logistic-regression and XGBoost SHAP; XGBoost frequency |
| 6.93–6.95 | XGBoost SHAP; XGBoost gain and frequency |
| 7.28–7.33 | XGBoost SHAP; random-forest impurity importance; XGBoost gain and frequency |
| 7.41–7.47 | XGBoost SHAP; XGBoost gain and frequency |
| 7.70–7.76 | XGBoost SHAP; XGBoost gain and frequency |

**Table S.11.**
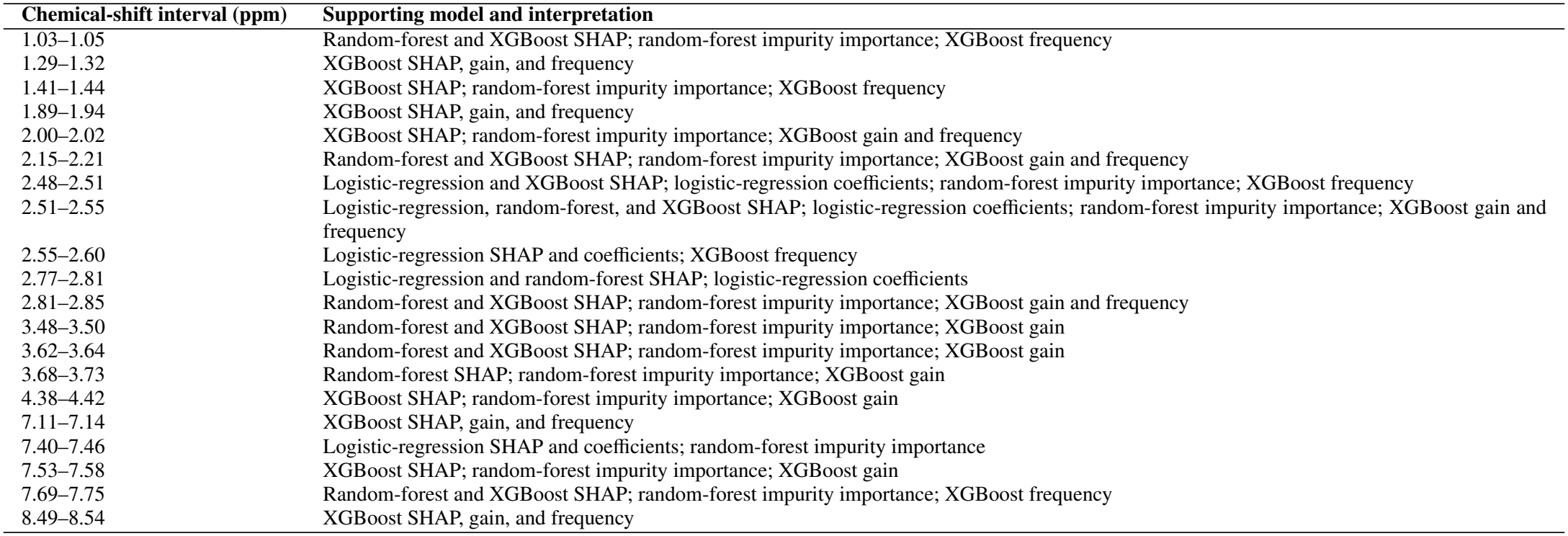
Complete set of urinary spectral regions identified among the 20 highest-ranked features by at least three of the seven feature rankings. The seven rankings comprised SHAP values for logistic regression, random forest, and XGBoost; logistic-regression coefficients; random-forest impurity importance; and XGBoost importance based on gain and frequency.

**Table S.12.** Hyperparameters, Fully Connected autoencoder.

| **Sample type** | **Model** | *η* | *β*<sub>1</sub> | *β*<sub>2</sub> | *ϵ* | **Batch Size** | **Epochs** |
|---|---|---|---|---|---|---|---|
| Fecal and Urinary | Fully connected | 0.001 | 0.9 | 0.999 | 10<sup>−7</sup> | 32 | 200 |

**Table S.13.** Layer-specific parameters for the Fully Connected Autoencoder, Feces. In bold the parameters found with the grid parameters search.

| Layer | Filters / Nodes | Activation function | Dropout |
|---|---|---|---|
| Input | N features | linear | 0 |
| Layer 1 | 512 | **relu** | 0.3 |
| Layer 2 | 256 | swish | 0.1 |
| Layer 3 | 128 | swish | 0.1 |
| Layer 4 | 64 | swish | 0.05 |
| Bottleneck | 32 | **tanh** | 0 |
| Layer 6 | 64 | swish | 0.05 |
| Layer 7 | 128 | swish | 0.1 |
| Layer 8 | 256 | swish | 0.1 |
| Layer 9 | 512 | **tanh** | 0.2 |
| Output | N features | **relu** | 0 |

**Table S.14.** Layer-specific parameters for the Fully Connected Autoencoder, Urines. In bold the parameters found with the grid parameters search.

| Layer | Filters / Nodes | Activation function | Dropout |
|---|---|---|---|
| Input | N features | linear | 0 |
| Layer 1 | 512 | **tanh** | 0.3 |
| Layer 2 | 256 | swish | 0.1 |
| Layer 3 | 128 | swish | 0.1 |
| Layer 4 | 64 | swish | 0.05 |
| Bottleneck | 32 | **tanh** | 0 |
| Layer 6 | 64 | swish | 0.05 |
| Layer 7 | 128 | swish | 0.1 |
| Layer 8 | 256 | swish | 0.1 |
| Layer 9 | 512 | **tanh** | 0.2 |
| Output | N features | **tanh** | 0 |

**Table S.15.**
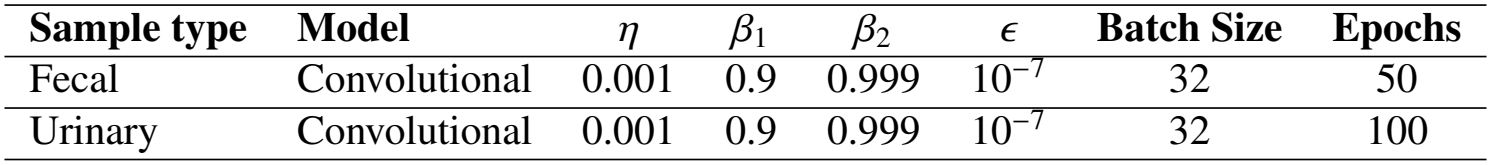
Hyperparameters, One-Dimensional Convolutional Autoencoder.

**Table S.16.** Layer-specific parameters for the One-Dimensional Convolutional Autoencoder, Feces. In bold the parameters found with the grid parameters search.

| Layer | Filters / Nodes | Kernel | Activation function |
|---|---|---|---|
| Input | N features | input-no | linear |
| Layer 2 | 256 | **3** | **tanh** |
| Layer 3 | 128 | **3** | **swish** |
| Bottleneck | 64 | **3** | **tanh** |
| Layer 5 | 128 | **3** | **swish** |
| Layer 6 | 256 | **3** | **tanh** |
| Output | N features | **3** | **sigmoid** |

**Table S.17.** Layer-specific parameters for the One-Dimensional Convolutional Autoencoder, Urines. In bold the parameters found with the grid parameters search.

| Layer | Filters / Nodes | Kernel | Activation function |
|---|---|---|---|
| Input | N features | input-no | linear |
| Layer 2 | 256 | **3** | **relu** |
| Layer 3 | 128 | **3** | **tanh** |
| Bottleneck | 64 | **3** | **tanh** |
| Layer 5 | 128 | **3** | **relu** |
| Layer 6 | 256 | **3** | **relu** |
| Output | N features | **3** | **sigmoid** |

**Table S.18.** External parameters, Multiscale Hybrid Convolutional Autoencoder. In bold the parameters found with optuna.

| **Sample type** | **Model** | *η* | *β*<sub>1</sub> | *β*<sub>2</sub> | *ϵ* | **Batch Size** | **Epochs** |
|---|---|---|---|---|---|---|---|
| Fecal | Multi-Scale | **0.001** | 0.9 | 0.999 | 10<sup>−7</sup> | 32 | **143** |
| Urinary | Multi-Scale | **0.001** | 0.9 | 0.999 | 10<sup>−7</sup> | 32 | **220** |

**Table S.19.** Layer-specific parameters for the Multiscale Hybrid Convolutional Autoencoder, Feces. In bold the parameters found with optuna.

| Layer | Filters / Nodes | Kernel | Activation function |
|---|---|---|---|
| Input | N features | input-no | linear |
| Conv 1 | **491** | 3-5-7 | **tanh** |
| Conv 2 | **478** | **3** | **tanh** |
| Conv 3 | **204** | **3** | **tanh** |
| Conv 4 | 1 | **3** | **tanh** |
| Concatenation and flatten |  |  |  |
| Conv 5 | 1 | **3** | **tanh** |
| Dense 1 | **177** | dense-layer | **elu** |
| Bottleneck | **123** | dense-layer | **elu** |
| Dense 3 | **177** | dense-layer | **elu** |
| Dense 4 | N features | dense-layer | **tanh** |
| Reshape |  |  |  |
| Conv 6 | **204** | **3** | **tanh** |
| Conv 7 | **478** | **3** | **tanh** |
| Conv 8 | **491** | **3** | **tanh** |
| Output | 1 | **3** | **selu** |

**Table S.20.** Layer-specific parameters for the Multiscale Hybrid Convolutional Autoencoder, Urines. In bold the parameters found with optuna.

| Layer | Filters / Nodes | Kernel | Activation function |
|---|---|---|---|
| Input | N features | input-no | linear |
| Conv 1 | **207** | 3-5-7 | **elu** |
| Conv 2 | **199** | **5** | **elu** |
| Conv 3 | **84** | **5** | **elu** |
| Conv 4 | 1 | **5** | **elu** |
| Concatenation and flatten |  |  |  |
| Conv 5 | 1 | **3** | **elu** |
| Dense 1 | **51** | dense-layer | **elu** |
| Bottleneck | **38** | dense-layer | **elu** |
| Dense 3 | **51** | dense-layer | **elu** |
| Dense 4 | N features | dense-layer | **elu** |
| Reshape |  |  |  |
| Conv 6 | **84** | **3** | **elu** |
| Conv 7 | **199** | **3** | **elu** |
| Conv 8 | **207** | **3** | **elu** |
| Output | 1 | **3** | **tanh** |

## References

[1] D. C. Baumgart, S. R. Carding, Inflammatory bowel disease: cause and immunobiology, The Lancet 369 (2007) 1627–1640.

[2] U. cdc, Inflammatory bowel disease (ibd) basics, 2024. URL: https://www.cdc.gov/inflammatory-bowel-disease/about/index.html.

[3] U. Health, Ulcerative colitis vs crohn’s disease, 2026. URL: https://www.uclahealth.org/medical-services/gastro/ibd/patient-resources/ulcerative-colitis-vs-crohns-disease.

[4] A. Vich Vila, F. Imhann, V. Collij, S. A. Jankipersadsing, T. Gurry, Z. Mujagic, A. Kurilshikov, M. J. Bonder, X. Jiang, E. F. Tigchelaar, et al., Gut microbiota composition and functional changes in inflammatory bowel disease and irritable bowel syndrome, Science translational medicine 10 (2018) eaap8914.

[5] J. P. Thomas, D. Modos, S. M. Rushbrook, N. Powell, T. Korcsmaros, The emerging role of bile acids in the pathogenesis of inflammatory bowel disease, Frontiers in immunology 13 (2022) 829525.

[6] C. Pereira, D. Grácio, J. P. Teixeira, F. Magro, Oxidative stress and dna damage: implications in inflammatory bowel disease, Inflammatory bowel diseases 21 (2015) 2403–2417.

[7] F. Gomollón, A. Dignass, V. Annese, H. Tilg, G. V. Assche, J. O. Lindsay, L. Peyrin-Biroulet, G. J. Cullen, M. Daperno, T. Kucharzik, F. Rieder, S. Almer, A. Armuzzi, M. Harbord, J. Langhorst, M. Sans, Y. Chowers, G. Fiorino, P. Juillerat, G. J. Mantzaris, F. Rizzello, S. Vavricka, P. Gionchetti, o. b. o. ECCO, 3rd european evidence-based consensus on the diagnosis and management of crohn’s disease 2016: Part 1: Diagnosis and medical management, Journal of Crohn’s and Colitis 11 (2017) 3–25.

[8] NHS, Crohn’s disease, 2025. URL: https://www.nhs.uk/conditions/crohns-disease/.

[9] NHS, Diagnosis - ulcerative colitis, 2026. URL: https://www.nhs.uk/conditions/ulcerative-colitis/diagnosis/.

[10] S. T. Kothari, R. J. Huang, A. Shaukat, D. Agrawal, J. L. Buxbaum, S. M. A. Fehmi, D. S. Fishman, S. R. Gurudu, M. A. Khashab, L. H. Jamil, et al., Asge review of adverse events in colonoscopy, Gastrointestinal endoscopy 90 (2019) 863–876.

[11] T. R. Levin, C. Conell, J. A. Shapiro, S. G. Chazan, M. R. Nadel, J. V. Selby, Complications of screening flexible sigmoidoscopy, Gastroenterology 123 (2002) 1786–1792.

[12] M. Shehab, L. Abualigah, Q. Shambour, M. A. Abu-Hashem, M. K. Y. Shambour, A. I. Alsalibi, A. H. Gandomi, Machine learning in medical applications: A review of state-of-the-art methods, Computers in Biology and Medicine 145 (2022) 105458.

[13] S. Kraszewski, W. Szczurek, J. Szymczak, M. Reguła, K. Neubauer, Machine learning prediction model for inflammatory bowel disease based on laboratory markers. working model in a discovery cohort study, Journal of Clinical Medicine 10 (2021) 4745.

[14] J. T. Bjerrum, Y. L. Wang, J. B. Seidelin, O. H. Nielsen, Ibd metabonomics predicts phenotype, disease course, and treatment response, eBioMedicine 71 (2021) 103551.

[15] N. S. Stephens, J. Siffledeen, X. Su, T. B. Murdoch, R. N. Fedorak, C. M. Slupsky, Urinary nmr metabolomic profiles discriminate inflammatory bowel disease from healthy, Journal of Crohn’s and Colitis 7 (2013) e42–e48.

[16] A. Vich Vila, J. Zhang, M. Liu, K. N. Faber, R. K. Weersma, Untargeted faecal metabolomics for the discovery of biomarkers and treatment targets for inflammatory bowel diseases, Gut 73 (2024) 1909–1920.

[17] M.-L. Lei, G.-W. Bi, X.-L. Yin, Y. Wang, Z.-R. Sun, X.-R. Guo, H.-P. Zhang, X.-H. Zhao, F. Li, Y.-B. Yu, Targeted urinary metabolomics combined with machine learning to identify biomarkers related to central carbon metabolism for ibd, Frontiers in Molecular Biosciences 12 (2025) 1615047.

[18] M. Lussu, A. Noto, A. Masili, A. C. Rinaldi, A. Dessì, M. D. Angelis, A. D. Giacomo, V. Fanos, L. Atzori, R. Francavilla, The urinary 1h-NMR metabolomics profile of an italian autistic children population and their unaffected siblings, Autism Research 10 (2017) 1058–1066.

[19] M. Deidda, C. Piras, G. Binaghi, D. Congia, A. Pani, A. Boi, F. Sanna, A. Rossi, B. Loi, C. C. Dessalvi, L. Atzori, M. Porcu, G. Mercuro, Metabolomic fingerprint of coronary blood in STEMI patients depends on the ischemic time and inflammatory state, Scientific Reports 9 (2019) 312.

[20] A.-H. Emwas, R. Roy, R. T. McKay, L. Tenori, E. Saccenti, G. A. N. Gowda, D. Raftery, F. Alahmari, L. Jaremko, M. Jaremko, D. S. Wishart, NMR spectroscopy for metabolomics research, Metabolites 9 (2019) 123.

[21] B. Worley, R. Powers, Multivariate analysis in metabolomics, Current Metabolomics 1 (2013) 92–107.

[22] M. L. Santoru, C. Piras, A. Murgia, V. Palmas, T. Camboni, S. Liggi, I. Ibba, M. A. Lai, S. Orrù, S. Blois, A. L. Loizedda, J. L. Griffin, P. Usai, P. Caboni, L. Atzori, A. Manzin, Cross sectional evaluation of the gutmicrobiome metabolome axis in an italian cohort of IBD patients, Scientific Reports 7 (2017) 9523.

[23] T. D. Meyer, D. Sinnaeve, B. V. Gasse, E. Tsiporkova, E. R. Rietzschel, M. L. D. Buyzere, T. C. Gillebert, S. Bekaert, J. C. Martins, W. V. Criekinge, NMR-based characterization of metabolic alterations in hypertension using an adaptive, intelligent binning algorithm, Analytical Chemistry 80 (2008) 3783–3790.

[24] A.-H. Emwas, E. Saccenti, X. Gao, R. T. McKay, V. A. P. M. d. Santos, R. Roy, D. S. Wishart, Recommended strategies for spectral processing and post-processing of 1d 1h-NMR data of biofluids with a particular focus on urine, Metabolomics 14 (2018) 31.

[25] F. Dieterle, A. Ross, G. Schlotterbeck, H. Senn, Probabilistic quotient normalization as robust method to account for dilution of complex biological mixtures. application in 1H NMR metabonomics, Analytical Chemistry 78 (2006) 4281–4290.

[26] M. Sakurada, T. Yairi, Anomaly detection using autoen-coders with nonlinear dimensionality reduction, in: Proceedings of the MLSDA 2014 2nd Workshop on Machine Learning for Sensory Data Analysis, Association for Computing Machinery, 2014, pp. 4–11. doi:10.1145/2689746.2689747.

[27] G. Pang, C. Shen, L. Cao, A. van den Hengel, Deep learning for anomaly detection: A review, ACM Computing Surveys 54 (2021) 1–38.

[28] L. Brennan, Nmr-based metabolomics: From sample preparation to applications in nutrition research, Progress in Nuclear Magnetic Resonance Spectroscopy 83 (2014) 42–49.

[29] J. R. Taylor, An introduction to error analysis: the study of uncertainties in physical measurements, MIT Press, 2022.

[30] R. Szewczyk, C. Zieliński, M. Kaliczyńska, Progress in Automation, Robotics and Measuring Techniques, Springer, 2015.

[31] F. L. Gewers, G. R. Ferreira, H. F. D. Arruda, F. N. Silva, C. H. Comin, D. R. Amancio, L. d. F. Costa, Principal component analysis: A natural approach to data exploration, ACM Computing Surveys (CSUR) 54 (2021) 1–34.

[32] F. Pedregosa, G. Varoquaux, A. Gramfort, V. Michel, B. Thirion, O. Grisel, M. Blondel, P. Prettenhofer, R. Weiss, V. Dubourg, J. Vanderplas, A. Passos, D. Cournapeau, M. Brucher, M. Perrot, E. Duchesnay, Scikit-learn: Machine learning in Python, Journal of Machine Learning Research 12 (2011) 2825–2830.

[33] T. Chen, C. Guestrin, Xgboost: A scalable tree boosting system, in: Proceedings of the 22nd acm sigkdd international conference on knowledge discovery and data mining, 2016, pp. 785–794.

[34] M. Abadi, A. Agarwal, P. Barham, E. Brevdo, Z. Chen, C. Citro, G. S. Corrado, A. Davis, J. Dean, M. Devin, S. Ghemawat, I. Goodfellow, A. Harp, G. Irving, M. Isard, Y. Jia, R. Jozefowicz, L. Kaiser, M. Kudlur, J. Levenberg, D. Mané, R. Monga, S. Moore, D. Murray, C. Olah, M. Schuster, J. Shlens, B. Steiner, I. Sutskever, K. Talwar, P. Tucker, V. Vanhoucke, V. Vasudevan, F. Viégas, O. Vinyals, P. Warden, M. Wattenberg, M. Wicke, Y. Yu, X. Zheng, TensorFlow: Large-scale machine learning on heterogeneous systems, 2015. URL: https://www.tensorflow.org/, software available from tensorflow.org.

[35] R. Kohavi, A study of cross-validation and bootstrap for accuracy estimation and model selection, in: Ijcai, volume 2, Montreal, Canada, 1995, pp. 1137–1145.

[36] S. M. Lundberg, S.-I. Lee, A unified approach to interpreting model predictions, in: Advances in Neural Information Processing Systems, volume 30, 2017, pp. 4765–4774.

[37] J. Pei, G. Wang, Y. Li, L. Li, C. Li, Y. Wu, J. Liu, G. Tian, Utility of four machine learning approaches for identifying ulcerative colitis and crohn’s disease, Heliyon 10 (2024) e23439.

[38] H. Kim, J. E. Na, S. Kim, T.-O. Kim, S.-K. Park, C.-W. Lee, K. O. Kim, G.-S. Seo, M. S. Kim, J. M. Cha, J. S. Koo, D.-I. Park, A machine learning-based diagnostic model for crohn’s disease and ulcerative colitis utilizing fecal microbiome analysis, Microorganisms 12 (2024) 36.

[39] E. Mossotto, J. Boberska, J. J. Ashton, I. S. Stafford, G. Cheng, J. Baker, F. Borca, H. T. T. Phan, T. F. Coelho, R. M. Beattie, S. P. Claus, S. Ennis, Evidence of a genetically driven metabolomic signature in actively inflamed crohn’s disease, Scientific Reports 12 (2022) 14101.

